# Incremental value of routine blood markers for cognitive screening in Parkinson’s disease: a cross-cohort evaluation

**DOI:** 10.64898/2026.11.30.26369257

**Authors:** Jing Wang, Yanfang Chen, Kunpeng Xia

## Abstract

**Background:** Routine blood markers are accessible candidates for cognitive screening in Parkinson’s disease (PD), but their added value beyond basic information may depend on algorithm and cohort.

**Methods:** Models used 969 Parkinson’s Progression Markers Initiative training participants, 416 internal-test participants, and 197 Luoyang PD cohort external-validation participants. Positivity required Montreal Cognitive Assessment *<* 26 or Movement Disorder Society-sponsored revision of the Unified Parkinson’s Disease Rating Scale (MDS-UPDRS) I cognitive-impairment item score *≥* 1, with both observed. Six algorithms were crossed with age alone (Age-only set), five basic predictors (Basic set), and 21 basic and blood predictors (Full set), yielding 18 strategies. Each used 100 training-only tree-structured Parzen estimator trials. Full set minus Basic set differences used 2,000 paired outcome-stratified participant bootstrap samples.

**Results:** Internally, area under the receiver operating characteristic curve (AUROC) across algorithms was 0.540–0.560 for Age-only set, 0.549–0.588 for Basic set, and 0.513–0.581 for Full set, with all internal Full set minus Basic set intervals including zero. Externally, Full set had lower AUROC point estimates (0.607–0.687) than Basic set (0.701–0.728) and Age-only set (0.693–0.724) across all six algorithms. Difference intervals excluded zero for logistic regression (LR; *−*0.064, 95% confidence interval *−*0.124 to *−*0.004), support vector machine, XGBoost, and neural network. External Brier error decreased in LR, random forest, and CatBoost, increased in XGBoost and neural network, and was uncertain in support vector machine. External probability calibration was uneven across strategies, with LR slopes of 1.193–4.181 and compressed XGBoost probabilities.

**Conclusions:** The routine blood panel showed no consistent discrimination increment beyond basic information across six algorithms, while probability-error changes were algorithm-dependent and external calibration varied widely. Within-algorithm predictor-set comparisons and calibration assessment are needed before inferring screening value from routine-marker models.

## 1 Introduction

Cognitive impairment is a major non-motor manifestation of Parkinson’s disease (PD), with consequences for daily functioning, independence, and care needs [1]. Its clinical presentation reflects heterogeneous neurodegenerative processes, neurotransmitter dysfunction, and co-pathologies, which contribute to variation in cognitive profiles and disease course [2]. Definitive classification requires clinical and neuropsychological assessment [3]. Updated best practice guidelines place cognitive screening within a broader pathway of evaluation and management informed by clinical expertise and patient experience [4]. Readily available measurements are therefore practical candidates for identifying people who warrant further cognitive evaluation, provided that their added information is established against simple clinical references.

Routine blood tests provide accessible measures of hematological, inflammatory, and metabolic status. Recent work has linked a higher neutrophil-to-lymphocyte ratio (NLR) to faster cognitive decline in an early-PD cohort [5]. However, a separate Parkinson’s Progression Markers Initiative (PPMI) study of people with prodromal PD features found associations with motor impairment but no significant association between peripheral neutrophil or lymphocyte profiles and cognitive performance [6]. These findings concern different populations and outcomes, but together illustrate why the usefulness of a routine marker must be evaluated for the specific cognitive question and clinical setting.

Blood biomarker research also increasingly examines proteins related to neuronal injury and neurodegenerative co-pathology. A 2026 network meta-analysis identified differences in several candidate protein biomarkers between PD cognitive groups [7]. In the Early Parkinson’s Disease Longitudinal Singapore (PALS) cohort, machine-learning models incorporating serial neurofilament light chain (NfL) and total tau measurements were evaluated for cognitive decline during follow-up [8]. Plasma phosphorylated tau-217 (P-tau217) has also been associated with Alzheimer’s disease co-pathology and cognitive progression in PD, whereas another study of PD without dementia found no significant association with its cognitive-impairment outcome after correction [9, 10]. These studies support continued biomarker investigation while distinguishing specialized protein assays, repeated measurements, and longitudinal prognosis from a routine blood panel used for concurrent screening.

A marker’s predictive value depends on whether it improves performance beyond information already available without additional testing. An association with cognitive status, a high variable-importance rank, and an improvement in prediction are distinct forms of evidence. This distinction matters when age is strongly associated with the outcome and when evaluation cohorts differ in their clinical composition. Systematic review evidence has identified important validation weaknesses in machine-learning studies of cognitive impairment in PD [11]. A subsequent review of PD prognostic models identified recurring concerns about missing-data handling and external evaluation, and a 2026 scoping review further emphasized the need to examine development, validation, and calibration across clinical outcomes [12, 13]. Current methodological guidance similarly treats predictive performance, risk of bias, and applicability as questions that apply to both regression and machine-learning models [14, 15].

A recent study combined routine blood and demographic variables using PPMI data and reported external evaluation in a published hospital cohort from Luoyang, China [16]. For brevity, we refer to this published cohort as the Luoyang PD cohort (LY-PD) throughout this article. The availability of this external dataset offers an opportunity to examine the additional value of the blood panel in a new model-development analysis. Updated raw PPMI records permit development in a PD-only cohort with explicitly aligned cognitive, blood, and anthropometric measurements. Comparing nested predictor sets within the same modeling procedure separates the contribution of the additional measurements from differences between algorithms. Age-only and basic-information models can then show whether a full blood panel improves discrimination and probability accuracy in each evaluation setting.

We evaluated the incremental predictive value of routine blood markers for a concurrent composite cognitive-screening phenotype using updated PPMI data for development and internal testing and the LY-PD cohort for external validation. Six conventional algorithms were each applied to age alone (Age-only set), five demographic and anthropometric predictors (Basic set), and all 21 basic and blood predictors (Full set), giving 18 strategies. Comparing Full set with Basic set within each algorithm estimates the blood-panel increment while holding algorithm and evaluation participants constant. Logistic regression (LR) provided a linear reference, while the other five algorithms assessed robustness across modeling approaches. Age-only models and secondary predictor-set contrasts provided simpler references. We also examined age and outcome-component distributions to interpret internal–external differences, recognizing the influence of case mix on model discrimination [17].

## 2 Materials and methods

### 2.1 Study design and data sources

This retrospective cross-sectional classification study used two datasets: updated raw PPMI records for model development and internal testing, and a published cohort of 197 participants with PD for external validation (Figure 1). PPMI provides an international observational biomarker resource [18]. The selected PPMI cognitive-assessment episodes spanned July 2010 to June 2026. The external LY-PD cohort comprised patients recruited at the First Affiliated Hospital of Henan University of Science and Technology (FAHHAUST), Luoyang, China, during 2020–2024, as described in its source publication [16]. The source publication labeled this dataset FAHHAUST-PD. Study size was determined by the available participants meeting the eligibility criteria in each source.

**Figure 1.**
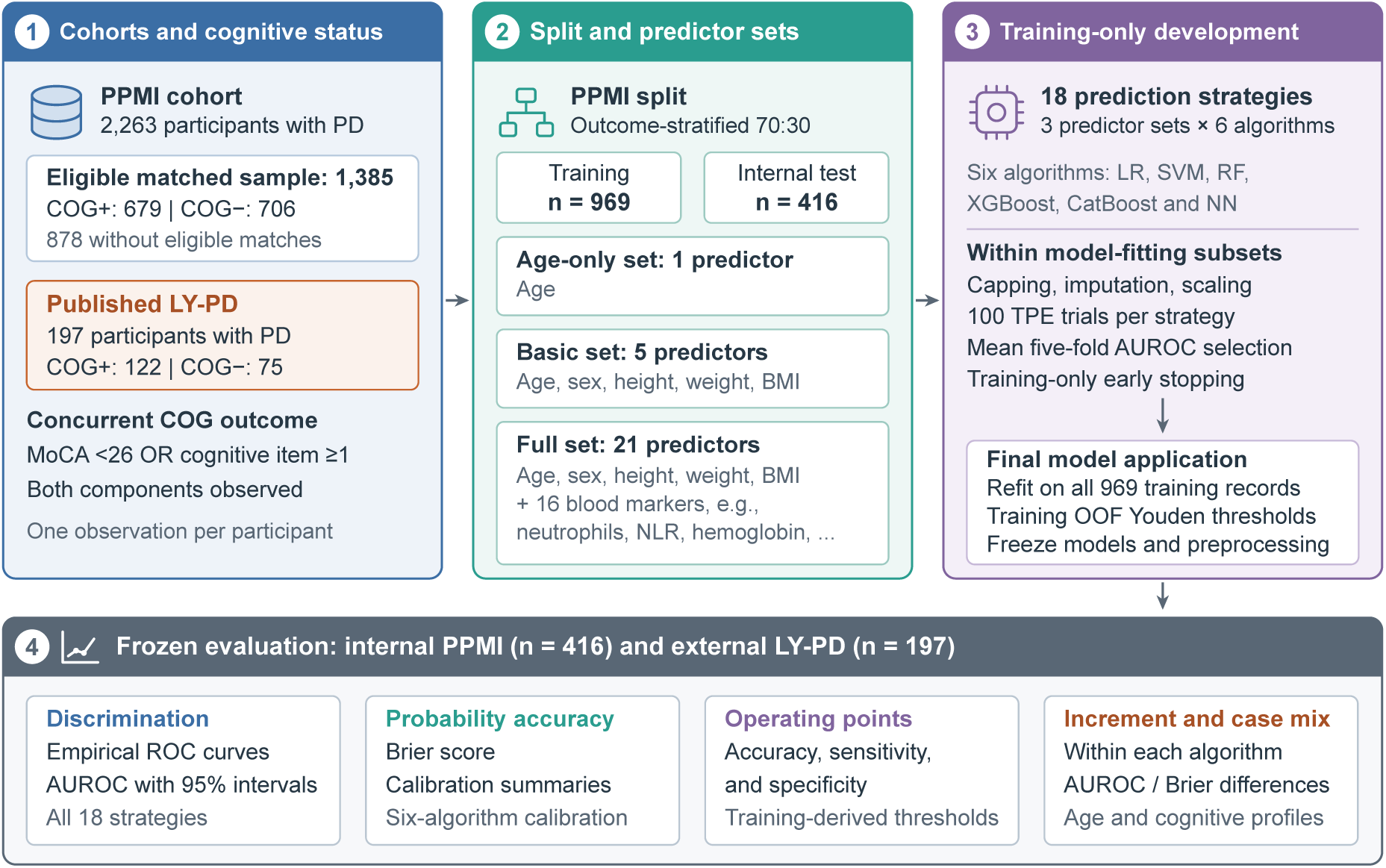
Study design and complete algorithm–predictor-set workflow. The three predictor sets contain age alone, five basic variables, and all 21 basic and blood predictors. Each of six algorithms is crossed with all three sets, yielding 18 strategies on the same 969 training, 416 internal-test, and 197 external participants. Preprocessing, the 100-trial searches, stopping choices, and OOF thresholds use training data only. Each algorithm is compared with its own reduced-input counterpart, and frozen models are evaluated on both held-out cohorts. **Abbreviations:** PPMI, Parkinson’s Progression Markers Initiative; LY-PD, Luoyang PD cohort; PD, Parkinson’s disease; COG, composite cognitive-screening outcome; MoCA, Montreal Cognitive Assessment; BMI, body mass index; NLR, neutrophil-to-lymphocyte ratio; LR, logistic regression; SVM, support vector machine; RF, random forest; NN, neural network; AUROC, area under the receiver operating characteristic curve; ROC, receiver operating characteristic; OOF, out-of-fold; TPE, tree-structured Parzen estimator.

The PPMI analysis used raw clinical and laboratory exports dated 13 October 2026, downloaded on 14 October 2026 under the PPMI Data Use Agreement. The published LY-PD worksheet was re-downloaded on 14 October 2026 and verified to match the analysis input. Participant-status, age-at-visit, demographics, Montreal Cognitive Assessment (MoCA), Movement Disorder Society-sponsored revision of the Unified Parkinson’s Disease Rating Scale (MDS-UPDRS) I, vital-signs, and current and archived blood chemistry/hematology tables were linked by participant identifier and assessment month. The PPMI study was approved by the institutional review board or ethics committee of each participating site, and all participants provided written informed consent [18]. The LY-PD source study was approved by the Ethics Committee of the First Affiliated Hospital of Henan University of Science and Technology (approval no. 2024-496), and its participants provided written informed consent [16]. The present study was a secondary analysis of existing de-identified data and involved no new participant recruitment, intervention, or collection of identifiable information. The authors did not have access to information that could identify individual participants during or after data collection. The reporting structure was informed by the Transparent Reporting of a multivariable prediction model for Individual Prognosis Or Diagnosis + Artificial Intelligence (TRIPOD+AI) statement [19] (S2 File). For an ancillary comparison, we reconstructed two resampling workflows using the earlier publication’s released PPMI table [16], as detailed in S1 File (Supplementary Materials). The workflows used different test samples and were compared without a paired effect test.

### 2.2 Participants and temporal alignment

The PPMI cohort was restricted to participants classified as PD in the participant-status table, with one observation retained per participant. Eligible observations required a valid MoCA total score [20] and a valid MDS-UPDRS cognitive-impairment item score, NP1COG [21], no more than two calendar months apart. The later assessment month defined the index month. At least one candidate blood measurement had to be available in the index month or the preceding two months, and the blood month could not follow the MoCA month. The earliest eligible episode was selected, prioritizing closer cognitive-component and blood matches, concordant visit identifiers, and greater laboratory coverage when needed.

Height and weight were obtained together from the nearest complete, valid vital-signs record within three calendar months before or after the index month. Candidate records required a finite height of 100–250 cm, inclusive, and a finite positive weight; invalid candidates were excluded before matching. When no valid complete pair was available within the window, anthropometry was treated as missing and the participant was retained. Equal-distance matches favored the same visit identifier and then the earlier record. Body mass index (BMI) was recalculated only from the selected valid pair as weight in kilograms divided by squared height in meters. Participant allocation and outcome labels were unchanged by these measurement rules. Conflicting values within identical participant–visit–month–measurement keys were treated as unavailable; otherwise, a unique observed value was retained. Current laboratory records took precedence over archived records for identical keys. Analyte values with incompatible recorded units were set to missing. Participants with incomplete predictors remained eligible for imputation using parameters estimated in the training set. The external sample used the published participant-level records and corresponding shared variables.

### 2.3 Outcome and predictor sets

The composite cognitive-screening outcome (COG) was defined by a MoCA total score below 26 *or* an NP1COG score of at least 1. COG-negative participants had MoCA scores of at least 26 and NP1COG scores of 0. Both components had to be observed and valid: MoCA ranged from 0 to 30 and NP1COG from 0 to 4. Outcome components were not imputed. The published external labels were retained after confirming agreement with this rule. The target was a concurrent composite cognitive-screening phenotype.

Three nested predictor sets were evaluated in the same participants. Age-only set contained age alone. Basic set contained age, sex, height, weight, and BMI. Full set added 16 blood predictors to Basic set, giving 21 predictors in total. The blood panel comprised basophils, eosinophils, hemoglobin, lymphocytes, monocytes, NLR, neutrophils, platelets, red blood cell count, serum chloride, glucose, potassium, sodium, uric acid, total protein, and white blood cell count. NLR required a positive lymphocyte denominator. MoCA, NP1COG, and identifiers were excluded from predictors. Every algorithm was fitted separately to each set; fewer predictors did not change eligibility or create complete-case subsets. The principal increment was Full set minus Basic set within each algorithm. Basic set minus Age-only set and Full set minus Age-only set were secondary comparisons.

### 2.4 Predictor validity and missing-data handling

Age outside 18–100 years, height outside 100–250 cm, nonfinite or nonpositive weight, nonpositive laboratory measurements requiring positive values, invalid sex codes, and leukocyte subtype counts outside zero to total white blood cell count were treated as missing. BMI was unavailable when either component was unavailable. These rules removed invalid measurements rather than participants; valid extreme positive values were not deleted solely because they were sample minima or maxima. Within each fitting subset, continuous predictors were capped at the first and 99th percentiles and imputed by their medians, sex was imputed by its mode when included, and all included predictors (including binary sex) were standardized to zero mean and unit variance using fitting-subset means and standard deviations. Only the columns used by each strategy were processed; the age-only set had no sex-mode operation. The resulting transformations were applied to the corresponding validation or evaluation sample. Predictor-specific missingness is reported in Table S1 in S1 File. Descriptive anthropometric and blood summaries used observed medians and quartiles before imputation and capping.

### 2.5 Model development across algorithms and predictor sets

Eligible PPMI participants were divided into a 70% training sample and a 30% internal test sample, stratified by COG, using random seed 20261014. The six algorithms were L2-penalized LR (L-BFGS solver, maximum 3,000 iterations), support vector machine (SVM) [22] (probability estimates obtained via internal five-fold cross-validated Platt scaling, SVC(probability=True)), random forest (RF) [23], extreme gradient boosting (XGBoost) [24], CatBoost [25], and a neural network (NN) implemented as an ordinary multilayer perceptron with three rectified linear unit (ReLU) hidden layers. Crossing these algorithms with the three predictor sets produced 18 strategies. All used the same training participants and five outcome-stratified cross-validation folds. No feature selection, class weighting, or outcome-based resampling was used.

Each strategy underwent an independent 100-trial Optuna tree-structured Parzen estimator (TPE) search with 10 startup trials and seed 20261014 [26], maximizing arithmetic mean validation-fold AUROC. The search space was the same across predictor sets within each algorithm. LR searched inverse L2 strength *C* from 10*^−^*^4^ to 10^3^ on a logarithmic scale. SVM searched linear and radial-basis-function kernels. NN tuning covered the widths of three hidden layers, Adam learning rate, L2 regularization, and batch size. Full search spaces and all 18 selected configurations, operating thresholds, and stopping counts are reported in Tables S2A–S2B in S1 File. The initial analysis comprised LR with all three predictor sets and the other five algorithms with Full set, yielding eight strategies. The complete factorial evaluation was an exploratory extension after the initial held-out results had been examined. These eight compatible fits were reused after checking protocol and input compatibility; the other ten reduced-input strategies were trained with the same seed, fixed development protocol, and software environment.

XGBoost and CatBoost used a stratified 90:10 split within each cross-validation fitting subset for early stopping, with a 5,000-tree cap and patience 50, monitoring AUROC. NN used an analogous training-only stopping split, a 300-epoch cap, and patience 30, monitoring binary cross-entropy. Preprocessing parameters were estimated from the rows used to fit each model, and the stopping and scored validation samples were transformed using those parameters. After hyperparameter selection, a separate 90:10 split of the 969 training participants determined final tree or epoch counts. The models and preprocessing were then refitted on all 969 participants with those counts fixed. For LR, SVM, and RF, the final fit used all training participants without early stopping. Each final model was applied unchanged to both evaluation samples. Hyperparameter selection, stopping choices, and classification thresholds used only the PPMI training sample.

### 2.6 Performance measures and statistical analysis

AUROC was the primary discrimination measure. Empirical receiver operating characteristic (ROC) curves displayed sensitivity–specificity tradeoffs using the retained probabilities in each evaluation sample. Accuracy, sensitivity, and specificity used the threshold maximizing the Youden index in training out-of-fold (OOF) predictions from the selected configuration. Each model’s threshold was fixed for both evaluation samples; a threshold of 0.5 was summarized separately. These training OOF predictions determined operating thresholds and were not treated as an independent nested estimate of generalization performance. The Brier score measured mean squared probability error, with lower values indicating better probability accuracy. Calibration was described by logistic regression of the outcome on predicted log odds, estimating an intercept and slope, and by an offset model estimating calibration-in-the-large with slope fixed at 1. For the three nested LR strategies, descriptive calibration plots used up to five probability-quantile groups per evaluation sample, with Wilson 95% intervals for the observed fractions. The calibration likelihood was fitted using centered and scaled predicted log odds and then transformed back to the original log-odds scale.

AUROC and Brier 95% percentile intervals used 2,000 outcome-stratified participant bootstrap samples within each evaluation cohort, preserving the observed positive and negative counts. The same participant indices were sampled across models to estimate paired AUROC and Brier differences. Calibration-in-the-large and slope intervals used 2,000 ordinary participant bootstrap samples per cohort, with the same resamples shared across strategies. Accuracy, sensitivity, and specificity used Wilson 95% intervals, with denominators of all participants, positive participants, and negative participants, respectively. The principal predictor-set comparison was 21 versus five predictors separately within all six algorithms. LR provided the linear reference, and the five other algorithms assessed whether the blood-panel increment depended on algorithm. The two comparisons against age alone were secondary. Bootstrap 95% intervals conditioned on the fitted models and were reported without multiplicity adjustment; no equivalence margin, formal cross-algorithm ranking test, or external model-selection step was prespecified. Age, outcome-component patterns, and MoCA distributions were summarized to describe case mix. Within each evaluation cohort, mean age was compared between COG groups using two-sided Welch t tests, with Holm correction across the two age comparisons. Model development used Python 3.12.15 and scikit-learn 1.5.1; performance and interval calculations used retained prediction arrays in Python 3.14.6. Complete package versions are reported under Software versions in S1 File, and the analysis code is publicly available at https://github.com/yuzhounh/pd-blood-cognitive-screening.

### 2.7 Anthropometric-handling sensitivity analysis

A separate anthropometric-handling sensitivity analysis covered the eight baseline strategies: LR with all three predictor sets and the five other algorithms with Full set. It repeated those eight 100-trial searches while retaining the original height, weight, and derived BMI from the single invalid training observation (an implausible recorded height of 5.0 cm below the 100 cm validity threshold, which produced an extreme derived BMI before cleaning). All other input cells, participant identifiers, outcome labels, development/test allocation, seeds, search spaces, software environment, and downstream training procedures were identical to the primary analysis. Both conditions re-estimated preprocessing parameters and repeated hyperparameter selection, early stopping where applicable, and final refitting. We compared the resulting performance and selected configurations across the full pipeline, with the cleaned condition remaining the primary analysis.

### 2.8 Use of generative artificial intelligence

During analysis scripting and manuscript preparation, the authors used ChatGPT (OpenAI) solely to assist with code development and language editing. All AI-assisted code was verified through automated consistency checks, unit tests, and independent execution against the frozen inputs and saved outputs, and all edited prose was reviewed and verified line by line by the authors. No generative artificial intelligence tool was used to generate, alter, or fabricate study data, statistical outputs, or scientific conclusions, and the authors take full responsibility for the final content.

## 3 Results

### 3.1 Participants and predictor coverage

Of 2,263 PPMI participants classified as PD, 1,385 met the cognitive-component and blood-timing requirements. The training sample contained 969 participants, including 475 COG-positive participants, and the internal test sample contained 416 participants, including 204 COG-positive participants. LY-PD included 197 participants, of whom 122 (61.9%) were COG-positive (Figure 1). Sample characteristics are shown in Table 1.

**Table 1.** Characteristics of the model-development and evaluation samples.

| **Characteristic** | **PPMI training** | **PPMI internal** | **LY-PD** |
|---|---|---|---|
| Participants | 969 | 416 | 197 |
| COG-positive | 475 (49.0%) | 204 (49.0%) | 122 (61.9%) |
| MoCA <26 only | 152 (15.7%) | 73 (17.5%) | 35 (17.8%) |
| Cognitive item ≥1 only | 202 (20.8%) | 89 (21.4%) | 47 (23.9%) |
| Both positive components | 121 (12.5%) | 42 (10.1%) | 40 (20.3%) |
| Male sex | 589 (60.8%) | 261 (62.7%) | 107 (54.3%) |
| Age, years | 63.27 (10.04) | 63.53 (10.05) | 68.01 (10.07) |
| Height, cm | 172 [165, 179] | 172 [165, 180] | 165 [160, 170] |
| Weight, kg | 78.40 [68.00, 88.90] | 79.40 [69.20, 91.45] | 63.00 [57.00, 70.00] |
| BMI, kg/m<sup>2</sup> | 26.16 [23.88, 29.41] | 26.74 [24.22, 29.70] | 23.23 [21.01, 25.00] |
| MoCA score | 26.64 (2.73) | 26.56 (2.80) | 24.92 (4.46) |
| Basophils, 10<sup>9</sup>/L | 0.04 [0.03, 0.06] | 0.04 [0.03, 0.06] | 0.02 [0.01, 0.03] |
| Eosinophils, 10<sup>9</sup>/L | 0.12 [0.08, 0.18] | 0.13 [0.08, 0.20] | 0.07 [0.03, 0.13] |
| Hemoglobin, g/L | 143 [134, 151] | 143 [134, 151] | 128 [119, 139] |
| Lymphocytes, 10<sup>9</sup>/L | 1.56 [1.26, 1.90] | 1.53 [1.27, 1.91] | 1.33 [1.02, 1.73] |
| Monocytes, 10<sup>9</sup>/L | 0.36 [0.29, 0.44] | 0.37 [0.30, 0.48] | 0.34 [0.26, 0.45] |
| NLR | 2.40 [1.85, 3.08] | 2.37 [1.88, 3.16] | 2.86 [1.98, 4.22] |
| Neutrophils, 10<sup>9</sup>/L | 3.73 [2.97, 4.60] | 3.83 [2.94, 4.77] | 3.92 [3.02, 5.02] |
| Platelets, 10<sup>9</sup>/L | 238.00 [204.00, 278.00] | 237.50 [206.00, 281.00] | 205.00 [164.00, 246.00] |
| RBC, 10<sup>12</sup>/L | 4.60 [4.40, 5.00] | 4.70 [4.40, 5.00] | 4.07 [3.73, 4.42] |
| Serum Chloride, mmol/L | 103.00 [101.00, 104.00] | 102.00 [101.00, 104.00] | 103.40 [101.21, 106.50] |
| Serum Glucose, mmol/L | 5.40 [5.00, 5.83] | 5.40 [5.00, 5.80] | 5.06 [4.58, 6.16] |
| Serum Potassium, mmol/L | 4.30 [4.10, 4.50] | 4.30 [4.10, 4.50] | 3.92 [3.70, 4.14] |
| Serum Sodium, mmol/L | 140.00 [139.00, 142.00] | 140.00 [139.00, 142.00] | 140.80 [138.00, 143.00] |
| Serum Uric Acid, *μ*mol/L | 297.00 [250.00, 349.00] | 298.00 [250.00, 356.00] | 243.00 [183.50, 289.50] |
| Total Protein, g/L | 70.00 [67.00, 73.00] | 70.00 [68.00, 73.00] | 64.75 [61.30, 69.03] |
| WBC, 10<sup>9</sup>/L | 5.92 [4.94, 7.03] | 6.01 [4.88, 7.13] | 5.84 [4.96, 7.08] |
| Missing age | 7 (0.7%) | 3 (0.7%) | 0 (0.0%) |
| Missing height/weight/BMI | 64 (6.6%) | 21 (5.0%) | 0 (0.0%) |
| Any missing blood predictor | 50 (5.2%) | 30 (7.2%) | 26 (13.2%) |

Values are *n* or *n* (%), mean (SD) for age and MoCA, and median [Q1, Q3] for anthropometry and blood predictors. Summaries use observed values before imputation or capping; percentages use the full sample denominator. The three positive-component rows partition COG-positive participants. **Abbreviations:** BMI, body mass index; MoCA, Montreal Cognitive Assessment; NLR, neutrophil-to-lymphocyte ratio; RBC, red blood cell count; WBC, white blood cell count; SD, standard deviation; Q1, first quartile; Q3, third quartile; PPMI, Parkinson's Progression Markers Initiative; LY-PD, Luoyang PD cohort; COG, composite cognitive-screening outcome.

Age was missing in seven training participants and three internal-test participants. After excluding invalid anthropometric measurements before matching, height, weight, and BMI were unavailable in 64 training participants (6.6%) and 21 internal-test participants (5.0%), and were complete externally. At least one blood predictor was missing or invalid in 50 training participants (5.2%), 30 internal-test participants (7.2%), and 26 external participants (13.2%). All eligible participants were retained, with unchanged development/test allocation. Predictor-specific missingness and validity handling are reported in Table S1 in S1 File.

Ancillary comparisons using the earlier publication’s released PPMI table [16], including the two resampling workflows, are reported in Tables S7–S8 in S1 File. This separate reconstruction retained the published inputs without the primary cohort’s anthropometric cleaning. The split-first workflow evaluated 256 observed test participants, whereas resampling before splitting produced 316 test records, including 63 synthetic test records; because the two workflows evaluated different test sets, they were summarized descriptively without a paired comparison.

### 3.2 Performance across the three predictor sets

The factorial evaluation comprised 18 strategies, each represented by 100 TPE trials. Within every algorithm, Age-only set, Basic set, and Full set used the same training and evaluation participants. Internal-test AUROC ranges were 0.540–0.560 for Age-only set, 0.549–0.588 for Basic set, and 0.513–0.581 for Full set (Figure 2A). External ranges were 0.693–0.724, 0.701–0.728, and 0.607–0.687, respectively (Figure 2B; Table S3 in S1 File). Each strategy had a higher external than internal AUROC point estimate.

**Figure 2.**
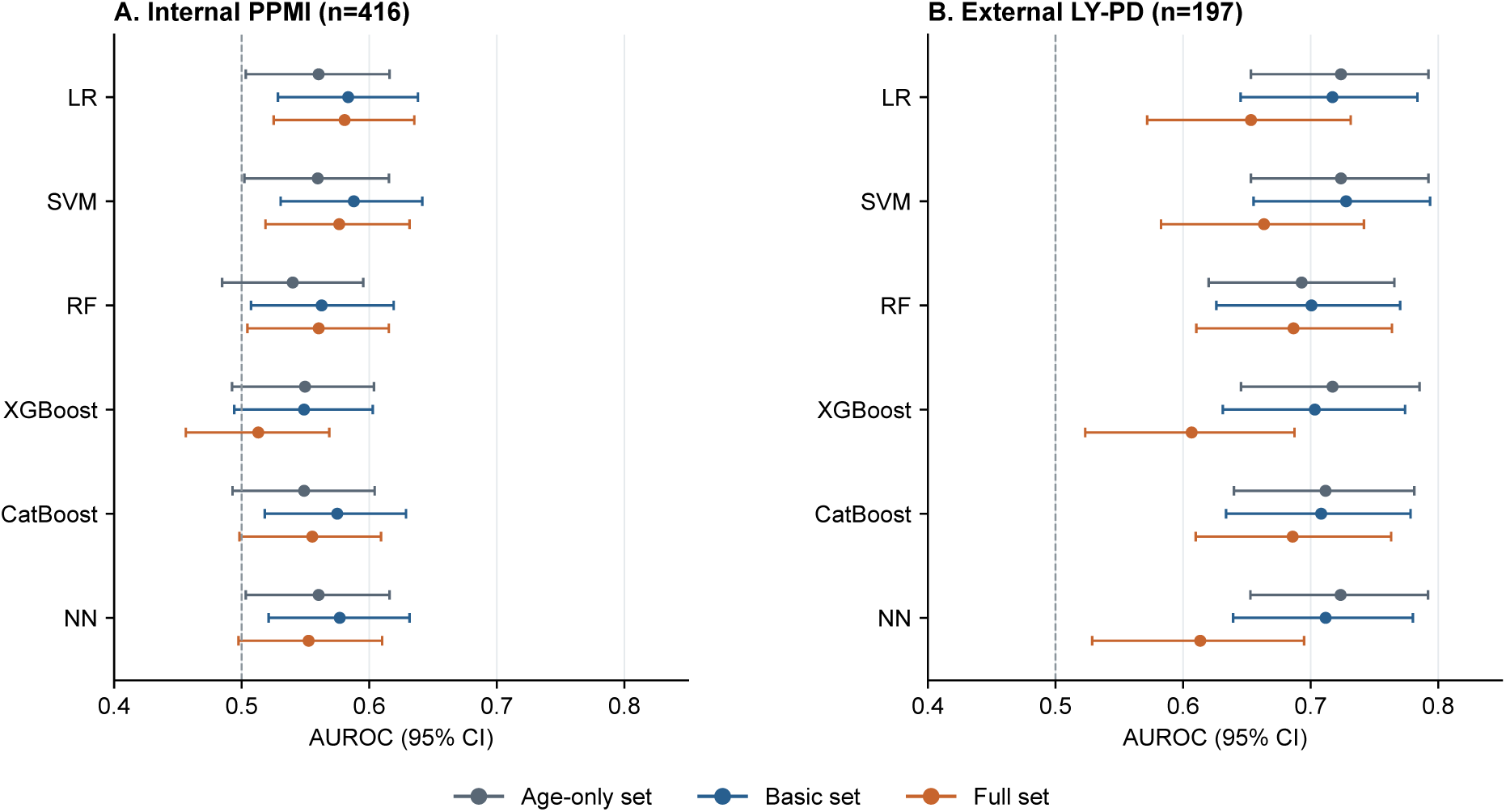
Discrimination of all 18 algorithm–predictor-set strategies. (A) Internal PPMI, *n* = 416. (B) External LY-PD, *n* = 197. Each algorithm row shows Age-only set (gray), Basic set (blue), and Full set (orange). Points are empirical AUROC and bars are 95% percentile intervals from 2,000 outcome-stratified participant bootstrap samples. The dashed line denotes AUROC 0.5, and algorithm and predictor-set order are fixed across panels. **Abbreviations:** PPMI, Parkinson’s Progression Markers Initiative; LY-PD, Luoyang PD cohort; LR, logistic regression; SVM, support vector machine; RF, random forest; NN, neural network; AUROC, area under the receiver operating characteristic curve; CI, confidence interval.

Among Full set strategies, LR had the highest internal AUROC point estimate, 0.581, while RF had the highest external point estimate, 0.687. Table 2 reports AUROC and Brier scores for these six models. The highest external AUROC point estimate among all 18 strategies was SVM with Basic set, 0.728. Complete performance, classification measures at both operating points, and ROC curves by algorithm are provided in Tables S3 and S5 and Figures S2–S3 in S1 File.

**Table 2.** Performance of the six algorithms using Full set.

| **Sample** | **Algorithm** | **AUROC (95% CI)** | **Brier (95% CI)** |
|---|---|---|---|
| Internal | LR | 0.581 (0.525 to 0.635) | 0.2484 (0.2370 to 0.2602) |
| Internal | SVM | 0.576 (0.519 to 0.632) | 0.2468 (0.2378 to 0.2562) |
| Internal | RF | 0.560 (0.504 to 0.615) | 0.2505 (0.2409 to 0.2602) |
| Internal | XGBoost | 0.513 (0.456 to 0.569) | 0.2499 (0.2499 to 0.2499) |
| Internal | CatBoost | 0.555 (0.498 to 0.609) | 0.2484 (0.2455 to 0.2514) |
| Internal | NN | 0.552 (0.498 to 0.610) | 0.2551 (0.2434 to 0.2659) |
| External | LR | 0.653 (0.572 to 0.731) | 0.2178 (0.2025 to 0.2333) |
| External | SVM | 0.663 (0.583 to 0.742) | 0.2209 (0.2089 to 0.2329) |
| External | RF | 0.687 (0.610 to 0.764) | 0.2192 (0.2050 to 0.2333) |
| External | XGBoost | 0.607 (0.523 to 0.687) | 0.2524 (0.2524 to 0.2524) |
| External | CatBoost | 0.686 (0.610 to 0.763) | 0.2375 (0.2332 to 0.2418) |
| External | NN | 0.613 (0.529 to 0.695) | 0.2245 (0.2109 to 0.2389) |

Intervals use 2,000 outcome-stratified participant bootstrap samples. Higher AUROC and lower Brier are favorable. For XGBoost with Full set, predicted probabilities were tightly compressed near 0.490; under outcome-stratified bootstrap with fixed class counts, the resulting Brier scores varied by less than 0.00005 across resamples, producing identical four-decimal confidence limits. **Abbreviations:** AUROC, area under the receiver operating characteristic curve; CI, confidence interval; LR, logistic regression; SVM, support vector machine; RF, random forest; NN, neural network.

### 3.3 Blood-panel increments within algorithms

All six algorithms had lower internal AUROC point estimates with Full set than with Basic set; their paired 95% confidence intervals (CIs) all included zero. The corresponding Brier differences were positive and their intervals also included zero (Table 3; Figure 3). Thus, no algorithm showed a clear internal discrimination or probability-error improvement from adding the blood panel under this design.

**Figure 3.**
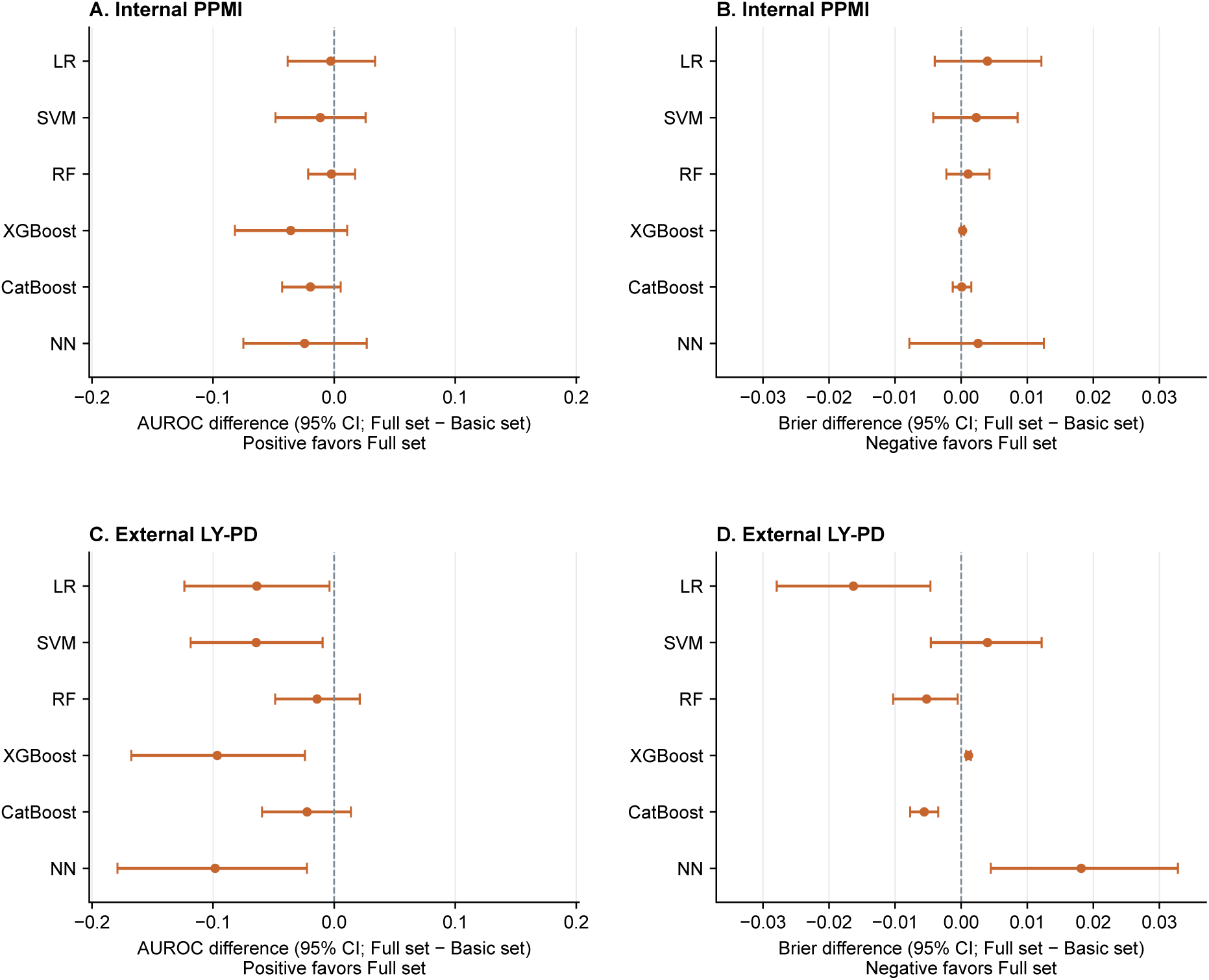
Within-algorithm blood-panel increments. Columns are AUROC and Brier differences; rows are the internal PPMI and external LY-PD cohorts. Every point is Full set minus Basic set for the same algorithm and evaluation participants. Error bars show 95% percentile confidence intervals from 2,000 paired outcome-stratified participant bootstrap samples. The zero line denotes no point difference. Positive AUROC and negative Brier favor Full set; the direction is not reversed between panels. **Abbreviations:** PPMI, Parkinson’s Progression Markers Initiative; LY-PD, Luoyang PD cohort; LR, logistic regression; SVM, support vector machine; RF, random forest; NN, neural network; AUROC, area under the receiver operating characteristic curve.

**Table 3.** Increment from adding blood predictors within each algorithm.

| **Sample** | **Algorithm** | **AUROC difference (95% CI)** | **Brier difference (95% CI)** |
|---|---|---|---|
| Internal | LR | −0.003 (−0.038 to 0.034) | 0.0040 (−0.0040 to 0.0121) |
| Internal | SVM | −0.011 (−0.048 to 0.026) | 0.0023 (−0.0042 to 0.0085) |
| Internal | RF | −0.002 (−0.021 to 0.017) | 0.0011 (−0.0022 to 0.0043) |
| Internal | XGBoost | −0.036 (−0.082 to 0.011) | 0.0002 (−0.00003 to 0.0005) |
| Internal | CatBoost | −0.020 (−0.043 to 0.005) | 0.0001 (−0.0013 to 0.0015) |
| Internal | NN | −0.024 (−0.075 to 0.027) | 0.0026 (−0.0078 to 0.0125) |
| External | LR | −0.064 (−0.124 to −0.004) | −0.0163 (−0.0279 to −0.0046) |
| External | SVM | −0.064 (−0.119 to −0.010) | 0.0040 (−0.0046 to 0.0122) |
| External | RF | −0.014 (−0.049 to 0.021) | −0.0052 (−0.0103 to −0.0005) |
| External | XGBoost | −0.097 (−0.168 to −0.024) | 0.0011 (0.0008 to 0.0015) |
| External | CatBoost | −0.022 (−0.060 to 0.014) | −0.0056 (−0.0077 to −0.0035) |
| External | NN | −0.098 (−0.179 to −0.022) | 0.0182 (0.0045 to 0.0328) |

Differences are Full set minus Basic set on the same evaluation participants. Positive AUROC and negative Brier differences favor Full set. Paired intervals use shared outcome-stratified participant bootstrap indices. Paired differences were calculated before rounding; additional decimal places preserve the sign of nonzero values that would otherwise round to zero.

Externally, all six Full set minus Basic set AUROC differences were negative. LR had a difference of *−*0.064 (95% CI *−*0.124 to *−*0.004), SVM *−*0.064 (*−*0.119 to *−*0.010), XGBoost *−*0.097 (*−*0.168 to *−*0.024), and NN *−*0.098 (*−*0.179 to *−*0.022). RF and CatBoost differences were *−*0.014 (*−*0.049 to 0.021) and *−*0.022 (*−*0.060 to 0.014), respectively.

External Brier differences were algorithm-dependent. Adding blood predictors reduced error for LR by *−*0.0163 (95% CI *−*0.0279 to *−*0.0046), RF by *−*0.0052 (*−*0.0103 to *−*0.0005), and CatBoost by *−*0.0056 (*−*0.0077 to *−*0.0035). Error increased for XGBoost by 0.0011 (0.0008 to 0.0015) and NN by 0.0182 (0.0045 to 0.0328). The SVM difference was 0.0040 (*−*0.0046 to 0.0122). Higher AUROC and lower Brier favor Full set, so the two measures did not indicate the same effect of adding predictors.

For the LR reference, external AUROCs were 0.724, 0.717, and 0.653 for Age-only set, Basic set, and Full set, with Brier scores of 0.2142, 0.2341, and 0.2178. Full set did not show a clear Brier advantage over Age-only set (difference 0.0035, 95% CI *−*0.0074 to 0.0146). Across algorithms, secondary comparisons against age alone showed no uniform external gain from adding basic anthropometry (Table S6 in S1 File). The lowest external Brier point estimate was NN with Basic set, 0.2064.

### 3.4 Case mix and probability calibration

Age separation between COG groups was larger externally (Figure S1 in S1 File). Mean ages of COG-positive and COG-negative participants were 71.08 and 63.01 years in LY-PD, a difference of 8.07 years, compared with 64.72 and 62.38 years internally, a difference of 2.34 years. The within-cohort differences remained significant after Holm correction (PPMI *P* = 0.018; LY-PD *P <* 0.001). Mean MoCA in COG-positive participants was 23.14 externally and 25.05 internally. Both positive components were present in 40 of 122 external positive participants (32.8%) and 42 of 204 internal positive participants (20.6%; Table 4).

**Table 4.**
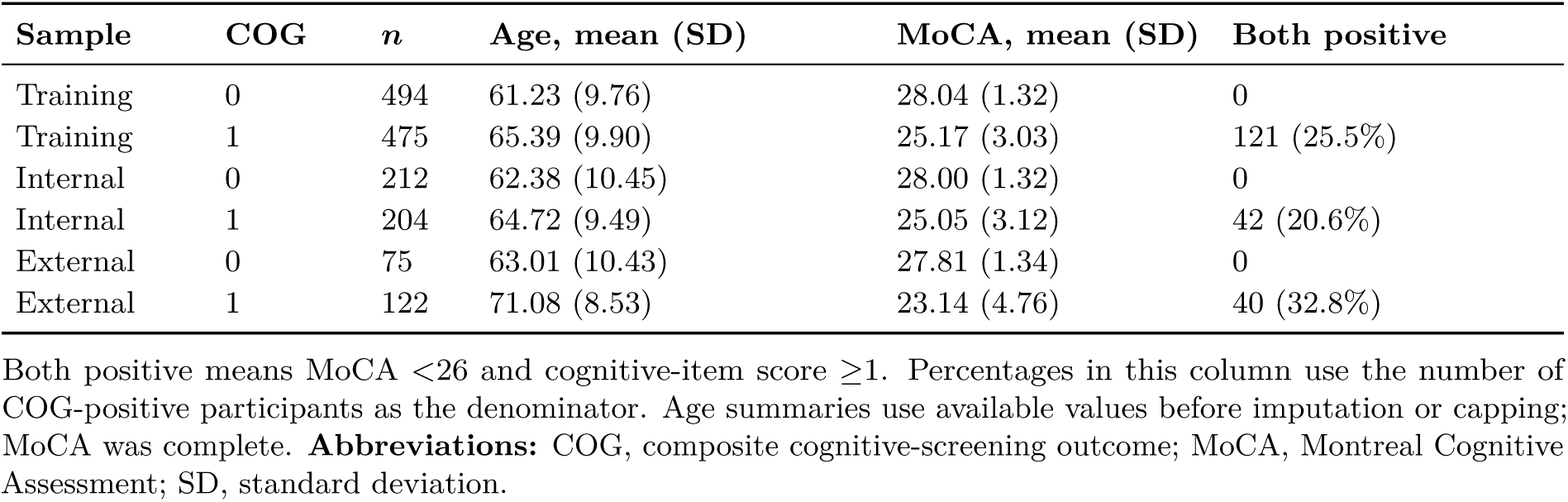
Age and cognitive-component distributions by outcome.

External calibration slopes for LR with Age-only set, Basic set, and Full set were 2.163 (95% CI 1.371 to 3.145), 4.181 (2.615 to 6.186), and 1.193 (0.643 to 1.867), respectively (Figure 4). Narrow score ranges produced much larger slopes for XGBoost with Basic set, 62.440 (37.049 to 91.201), and Full set, 453.112 (26.579 to 969.584). The latter probabilities ranged only from 0.4898 to 0.4906; large slopes on compressed log-odds scales reflect scale compression rather than clinical effect size. Every reported calibration interval had 2,000 estimable bootstrap fits. Numerical results for all 36 strategy–cohort combinations and plots for the other algorithms appear in Table S4 and Figures S4–S5 in S1 File.

**Figure 4.**
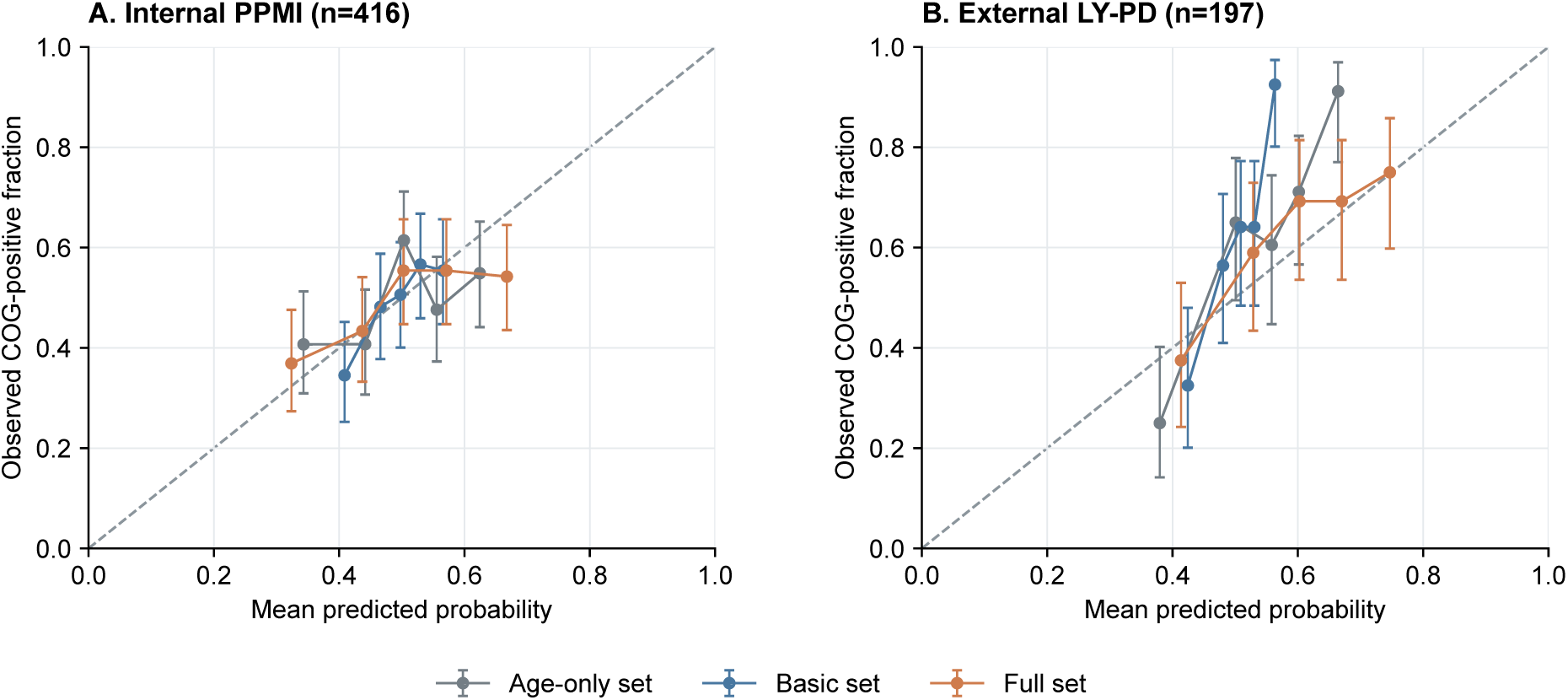
Calibration of LR across the three predictor sets. (A) Internal PPMI, *n* = 416. (B) External LY-PD, *n* = 197. Points show mean predicted probability and observed COG-positive fraction in up to five probability-quantile groups; bars are Wilson 95% intervals. Age-only set uses age alone, Basic set uses five demographic and anthropometric predictors, and Full set uses all 21 predictors. The dashed line denotes ideal calibration. Numerical calibration for all 18 strategies is reported in Table S4 and the other five algorithms are plotted in Figs S4–S5 in S1 File. **Abbreviations:** PPMI, Parkinson’s Progression Markers Initiative; LY-PD, Luoyang PD cohort; COG, composite cognitive-screening outcome; LR, logistic regression.

### 3.5 Anthropometric-handling sensitivity

The separately retained eight-strategy analysis showed that handling one invalid training record could affect preprocessing, tuning, and final performance (Table S9 in S1 File). For LR with Basic set, the external Brier score was 0.2209 with original measurements retained versus 0.2341 after cleaning, while Full set LR changed only from 0.2174 to 0.2178. Its Full set minus Basic set Brier interval therefore crossed zero in the retained-measurement condition (*−*0.0035, 95% CI *−*0.0138 to 0.0072) but not in the cleaned primary analysis.

## 4 Discussion

### 4.1 Principal findings

The complete comparison of three predictor sets across six algorithms found no discrimination increment from adding the 16 routine blood predictors to basic information. Full set minus Basic set AUROC point differences were negative for every algorithm in both evaluation cohorts. All internal intervals included zero; four external intervals excluded zero in the unfavorable direction. The unfavorable direction of the discrimination increment was therefore consistent across the six modeling approaches within this cohort and development design. Probability-error changes were less uniform: external Brier improved in LR, RF and CatBoost, worsened in XGBoost and NN, and was uncertain in SVM. These findings do not support treating a blood-panel increment as a single algorithm-independent property.

### 4.2 Discrimination and probability error across algorithms

The within-algorithm contrasts address the additional information in measurements without simultaneously changing the classifier. The factorial design also avoids inferring panel value from comparing a complex Full set model with a simple age-only LR. Despite substantial differences in selected configurations, none of the six algorithms had a higher external Full set AUROC point estimate than its own Basic set reference. Importantly, the external AUROC decline cannot be attributed solely to aggressive early stopping in boosted trees or neural networks, because LR and SVM—neither of which used early stopping—each showed an unfavorable external AUROC difference of *−*0.064 (95% CI *−*0.124 to *−*0.004 for LR; *−*0.119 to *−*0.010 for SVM).

Probability accuracy answered a different question. For LR, RF, and CatBoost, lower external Brier error accompanied lower AUROC after adding predictors. For XGBoost and NN, both measures were less favorable; SVM had an uncertain Brier difference. The lowest observed external Brier belonged to NN with Basic set, whereas the largest AUROC point estimate belonged to SVM with Basic set. Evaluating discrimination, probability accuracy, and intended use separately follows current prediction-model guidance [14].

Calibration further illustrates why ranking and probability accuracy require separate reporting. Full set XGBoost produced probabilities concentrated near 0.490, with external Brier 0.2524 and calibration slope 453.112. Its selected learning rate of approximately 0.00128 and three final trees were consistent with limited probability variation; XGBoost with Basic set also had compressed predictions and a slope of 62.440. Hyperparameter selection optimized AUROC, which rewards ranking rather than the spread or calibration of probabilities. These inflated slopes reflect probability compression on the log-odds scale, and neither a favorable Brier difference nor a slope near one alone determines an actionable screening threshold.

### 4.3 Sensitivity to anthropometric handling

Repeating the complete pipeline for the eight baseline strategies with the invalid training observation retained (an implausible recorded height of 5.0 cm yielding an extreme derived BMI) showed sensitivity to preprocessing and hyperparameter selection (Table S9 in S1 File). Only three input cells from one participant differed, yet the selected configuration changed in several models. Because the cross-validation AUROC surface was relatively flat across regularization settings—LR with Basic set selected *C* = 0.00435 after cleaning versus 0.04086 with the original measurements retained, although its best mean cross-validation AUROC differed by less than 0.00004—a single altered observation could redirect the Optuna TPE tuning trajectory. The stronger shrinkage coincided with higher external Brier error for this reference, while the full LR Brier score changed only slightly. Consequently, the clearer LR Brier increment after cleaning should not be interpreted as a large absolute improvement in the blood-panel model. The external AUROCs of SVM and XGBoost also changed markedly in opposite directions.

### 4.4 Relation to recent blood-biomarker evidence

The present findings address the incremental screening information in a combined routine panel. They can coexist with associations between individual blood markers and cognitive outcomes. Xiao and colleagues linked higher NLR to faster MoCA deterioration in early PD, whereas Jun and colleagues found no significant association between peripheral neutrophil or lymphocyte profiles and cognitive performance in a prodromal population [5, 6]. Differences in disease stage, cognitive outcome, and follow-up help define the questions answered by those reports. Our nested comparison adds a complementary question: whether routine blood measurements improve concurrent classification after the same participants’ basic characteristics are already included.

Specialized protein biomarkers address partly different biological processes. Tu and colleagues’ network meta-analysis reported group differences involving neuronal, inflammatory, and metabolic proteins, supporting their investigation as candidate markers [7]. Tropea and colleagues associated plasma P-tau217 with Alzheimer’s disease co-pathology and cognitive progression, while Kouchache and colleagues found no corrected association with cognitive impairment in their sample of PD without dementia [9, 10]. These findings are consistent with the importance of population and outcome definition when interpreting biomarker evidence. Accordingly, the absence of a routine-panel discrimination gain here applies specifically to standard hematological and biochemical analytes rather than specialized neurodegeneration assays.

The timing of biomarker information is also important. Mohammadi and colleagues evaluated models incorporating NfL and total tau measurements collected across follow-up in 193 PALS participants [8]. Such repeated measurements describe information that becomes available during follow-up; they answer a different question from classifying current cognitive status with routine clinical and blood measurements. Comparisons across this literature should therefore consider the assay, measurement schedule, reference predictors, cognitive outcome, and evaluation population together, rather than interpreting differences between published AUROCs as a ranking of biomarker classes.

### 4.5 Case mix and external discrimination

Age separation between COG groups differed markedly across cohorts: external positive and negative groups differed in mean age by 8.07 years, compared with 2.34 years internally. External COG-positive participants had lower MoCA scores and more often satisfied both positive components. The LR age-only strategy displayed the same external-over-internal discrimination pattern without using any blood information.

Case mix can change model discrimination even when model quality is unchanged [17]. A higher outcome prevalence alone does not increase AUROC when class-conditional score distributions remain fixed. Here, those conditional distributions and the cognitive-component patterns differed, while blood-panel distributions also shifted between the multicenter international PPMI cohort and the single-center Chinese LY-PD hospital sample (Table 1), reflecting differences in population demographics, recruitment, and unharmonized laboratory platforms and reference ranges. The findings therefore support interpreting higher external AUROC in the context of the age and cognitive profiles being separated, while recognizing that cross-cohort assay and site heterogeneity can erode routine blood-panel discrimination. The calibration slopes and Brier results further show why probability performance should accompany discrimination in external evaluations.

### 4.6 Comparison with the previous routine-marker study

Wang and Yan reported RF AUROC of 0.83 in their PPMI analysis and 71.57% accuracy in LY-PD [16]. Our Full set RF estimates were 0.560 internally and 0.687 externally, with 67.0% external accuracy. The external classification result coexisted with modest internal discrimination and external AUROC below age-only LR. The previous study did not establish a blood-panel increment relative to an age-only reference. Its Shapley additive explanations (SHAP) rankings of age, NLR, and uric acid describe contributions to fitted predictions; such attributions do not quantify added predictive value beyond basic information [27].

The ancillary findings provide context for interpreting the earlier report (Tables S7–S8 in S1 File). Resampling before evaluation partitioning can create optimistic scores, as demonstrated in methodological research [28]. The reconstructed scenarios illustrate this design concern without identifying the original study’s execution order. Their detailed methods and results are reported in S1 File, whereas the primary models in this study were developed using updated raw PPMI records.

### 4.7 Strengths and limitations

Strengths of this study include the participant-level development/test split, training-only preprocessing and hyperparameter tuning, unchanged transfer to an external clinical cohort, and paired within-algorithm comparisons across nested predictor sets in the same evaluation participants.

Several limitations define the scope of inference. First, the external LY-PD cohort (*n* = 197) came from a single hospital and was previously analyzed in the source publication; its sample size limits power to detect small discrimination increments, and overlapping confidence intervals do not establish equivalence. Differences in recruitment, population demographics, and unharmonized laboratory assays across international PPMI centers and the single external hospital could not be reconstructed and likely contributed to blood-panel distribution shifts without site-level harmonization. Second, the composite screening outcome (MoCA *<* 26 or NP1COG *≥* 1) is a concurrent screening phenotype rather than a formal Movement Disorder Society diagnosis of mild cognitive impairment in PD [3] or longitudinal cognitive decline, and month-level temporal alignment permitted brief intervals between cognitive, blood, and anthropometric assessments. Third, the full 18-strategy factorial matrix was an exploratory extension after initial eight-strategy results were observed, and bootstrap intervals conditioned on single-split fitted models without multiplicity adjustment or model-development uncertainty. As the anthropometric sensitivity analysis showed, even a single invalid training record can alter tuning and calibration across the pipeline, and uniform cleaning rules cannot guarantee that every remaining positive value is error-free. Finally, this study evaluated discrimination, probability accuracy, and fixed-threshold classification across six conventional algorithms rather than individual marker screening, prospective clinical impact, or cost-effectiveness.

### 4.8 Clinical and methodological implications

Accessible blood measurements remain relevant candidates for PD research, but a screening panel should demonstrate value beyond information already available at little cost. In the present samples, its additional measurements did not yield a stable discrimination advantage. Simple references, explicit endpoint definitions, independent evaluation, and case-mix assessment are therefore central to judging the clinical promise of routine-marker models. Variable-importance attributions and biological associations are distinct from evidence of incremental prediction.

Recent PD model reviews document gaps in validation and reporting across both conventional and more complex approaches [12, 13]. For cognitive care, the intended contribution of a blood-based model should be specified within the assessment pathway. The 2026 best practice guidelines emphasize structured cognitive evaluation and management that incorporates patient and care-partner perspectives [4]. The observed tradeoff between discrimination and Brier error, with probability-error changes that depend on algorithm, leaves the overall benefit of additional measurements unresolved for this screening task. The present comparison therefore supplies evidence for evaluating measurement burden and model performance together, while keeping formal cognitive assessment central to the clinical pathway. Reporting an external evaluation and using an advanced algorithm are useful research steps, but neither alone establishes suitability for clinical implementation [14, 15].

## 5 Conclusion

Across six algorithms applied to the same participants, adding 16 routine blood predictors to demographic and anthropometric information did not improve discrimination for the concurrent composite cognitive-screening outcome. External AUROC differences were negative for all six algorithms, with unfavorable intervals excluding zero in four. Brier error improved in some algorithms and worsened in others, so the probability-error findings do not support a uniform panel benefit. Higher external discrimination occurred alongside stronger age and cognitive-profile separation. The factorial comparisons, calibration results, and sensitivity to anthropometric handling support evaluating measurement burden against multiple performance dimensions rather than relying on a single model ranking. Evaluating whether routine or specialized blood markers improve cognitive care will require prospective studies with formal cognitive endpoints, defined clinical actions, and multi-site external validation.

## Declarations

### Author contributions

**Jing Wang**: Conceptualization, Methodology, Supervision, Writing – review and editing. **Yanfang Chen**: Data curation, Formal analysis, Writing – original draft. **Kunpeng Xia**: Software, Validation, Visualization.

### Data availability

The authors cannot redistribute individual-level data from the Parkinson’s Progression Markers Initiative (PPMI) under its Data Use Agreement. The PPMI records used in this analysis (RRID:SCR_006431; exports dated 13 October 2026) are available through the PPMI data portal after registration and acceptance of the applicable agreement. The external Luoyang PD cohort is available as the FAHHAUST-PD worksheet in Supplementary Multimedia Appendix 1 of Wang and Yan (2025).

### Code availability

The analysis code is publicly available at https://github.com/yuzhounh/pd-blood-cognitive-screening.

## Supporting information

S2 File. TRIPOD+AI reporting checklist

## Acknowledgments

We thank the PPMI participants, investigators, and study personnel for collecting and sharing the data used in this analysis. PPMI data were obtained on 14 October 2026 from the PPMI database (Research Resource Identifier: RRID:SCR_006431). For up-to-date information on the study, visit www.ppmi-info.org. PPMI is a public–private partnership funded by the Michael J. Fox Foundation for Parkinson’s Research and its funding partners: AbbVie, Alamar Biosciences, Aligning Science Across Parkinson’s (ASAP), Arrowhead Pharma, Arvinas, AskBio, BIAL, BioArctic, Biohaven, BlueRock Therapeutics, Bristol Myers Squibb, Calico Labs, Capsida Biotherapeutics, Critical Path Institute, DaCapo Brainscience, Denali, Edmond J. Safra Foundation, Eli Lilly, Gain Therapeutics, GE Healthcare, Genentech, GSK, Insitro, Johnson & Johnson Innovative Medicine, Lundbeck, Merck, Neumora, Neuron23, Novartis, Olink, Regeneron, Roche, Sanofi, Tenvie, UCB, Vanqua Bio, Voyager Therapeutics, and The Weston Family Foundation.

## Supporting information

**S1 File. Supplementary methods, tables, and figures.** Extended methodological details, software versions, complete performance, calibration, classification, secondary predictor-set comparisons, ancillary reconstruction analyses, and anthropometric sensitivity results (Tables S1–S9 and Figs S1–S5).

**S2 File. TRIPOD+AI reporting checklist.** Completed 27-item TRIPOD+AI checklist mapping each item to sections, tables, and figures in the manuscript and S1 File.

## References

[1] Aarsland D., Batzu L., Halliday G. M., Geurtsen G. J., Ballard C., Ray Chaudhuri K., and Weintraub D. Parkinson disease-associated cognitive impairment. Nature Reviews Disease Primers, 7(1):47, 2021.

[2] Oikonomou P., Akhoundi F. H., Olfati N., and Litvan I. Characteristics and mechanisms of cognitive impairment in Parkinson disease. Nature Reviews Neurology, 22(2):90–109, 2026.

[3] Litvan I., Goldman J. G., Troster A. I., Schmand B. A., Weintraub D., Petersen R. C., Mollenhauer B., Adler C. H., Marder K., Williams-Gray C. H., Aarsland D., Kulisevsky J., Rodriguez-Oroz M. C., Burn D. J., Barker R. A., and Emre M. Diagnostic criteria for mild cognitive impairment in Parkinson’s disease: Movement Disorder Society task force guidelines. Movement Disorders, 27(3):349–356, 2012.

[4] Pourzinal D., Brooks D., Sriram D., Mccann E., King J. M., Pachana N. A., Shrubsole K., Wood B., Lehn A., Marsh R., Liddle J., Mitchell L. K., O’Sullivan J. D., Tan E. C. K., Page N., Lobo E. H., Verreynne M.-L., Lenzen S., and Dissanayaka N. Best practice guidelines for the diagnosis, evaluation, and management of cognitive disorders in Parkinson’s disease. Age and Ageing, 55(3):afag063, 2026.

[5] Xiao Y., Ma Y., and Shang H. Association of neutrophil-to-lymphocyte ratio with incidence and disease progression in Parkinson’s disease. Neuroepidemiology, 60(2):228–238, 2026.

[6] Jun J.-S., Kang N., Byun K., Park K., and Kim R. Association of peripheral blood neutrophil-lymphocyte ratio with motor and cognitive function in prodromal Parkinson’s disease. Brain and Behavior, 15(12):e71141, 2025.

[7] Tu Y., Lu C., Wu B., Yang Y., Li J., Su Q., and Zhao Z. Potential protein blood-based biomarkers for cognitive dysfunction in Parkinson’s disease: a systematic review and network meta-analysis. Frontiers in Aging Neuroscience, 18:1724548, 2026.

[8] Mohammadi R., Ng S. Y. E., Tan J. Y., Ng A. S. L., Deng X., Choi X., Heng D. L., Neo S., Xu Z., Tay K.-Y., Au W.-L., Tan E.-K., Tan L. C. S., Greene W., Liakata M., and Saffari S. E. Machine learning integration of serial blood biomarkers enhances cognitive decline prediction in early Parkinson’s disease. npj Parkinson’s Disease, 12(1):87, 2026.

[9] Tropea T. F., Stevenson P. A., Flitter M., Meehan D., Morris A., Lu M., Iaccarino L., Collins E. C., Hodsdon M. E., Irwin D., Spindler M., Deik A., Dahodwala N., Cousins K. A. Q., Wolk D. A., Shaw L., Weintraub D., Lee E. B., Chen-Plotkin A., Mintun M., and Siderowf A. Association between plasma p-tau217 and Alzheimer’s copathology and cognitive decline in Parkinson’s disease. Annals of Neurology, 99(6):1428–1437, 2026.

[10] Kouchache T., Chan T., Sun S., Liu L., Delva A., Gan-Or Z., Rosa-Neto P., Gagnon J.-F., Dagher A., Postuma R. B., and Sharp M. Association between plasma phosphorylated tau-217 and cognition in Parkinson’s disease. Movement Disorders, 41(10):2699–2705, 2026.

[11] Altham C., Zhang H., and Pereira E. Machine learning for the detection and diagnosis of cognitive impairment in Parkinson’s disease: a systematic review. PLOS ONE, 19(5): e0303644, 2024.

[12] Li Y., McDonald-Webb M., McLernon D. J., Counsell C. E., and Macleod A. D. Systematic review of prognostic models in Parkinson’s disease. npj Parkinson’s Disease, 11(1):266, 2025.

[13] Eickholt L., Super M., Fioravante N., Yuan S., and Aamodt W. W. Evaluating multivariable clinical prediction models for Parkinson’s disease prognosis: a scoping review. Parkinsonism & Related Disorders, 109017, 2026. Online ahead of print.

[14] Riley R. D., Archer L., Snell K. I. E., Ensor J., Dhiman P., Martin G. P., Bonnett L. J., and Collins G. S. Evaluation of clinical prediction models (part 2): how to undertake an external validation study. BMJ, 384:e074820, 2024.

[15] Moons K. G. M., Damen J. A. A., Kaul T., Hooft L., Andaur Navarro C., Dhiman P., Beam A. L., Van Calster B., Celi L. A., Denaxas S., Denniston A. K., Ghassemi M., Heinze G., Kengne A. P., Maier-Hein L., Liu X., Logullo P., McCradden M. D., Liu N., Oakden-Rayner L., Singh K., Ting D. S., Wynants L., Yang B., Reitsma J. B., Riley R. D., Collins G. S., and van Smeden M. PROBAST+AI: an updated quality, risk of bias, and applicability assessment tool for prediction models using regression or artificial intelligence methods. BMJ, 388:e082505, 2025.

[16] Wang Z. and Yan J. Interpretable machine learning for cognitive impairment prediction in Parkinson’s disease: a multicenter validation study with SHAP analysis. Frontiers in Aging Neuroscience, 17:1688653, 2025.

[17] Vergouwe Y., Moons K. G. M., and Steyerberg E. W. External validity of risk models: use of benchmark values to disentangle a case-mix effect from incorrect coefficients. American Journal of Epidemiology, 172(8):971–980, 2010.

[18] Marek K., Chowdhury S., Siderowf A., Lasch S., Coffey C. S., Caspell-Garcia C., Simuni T., Jennings D., Tanner C. M., Trojanowski J. Q., Shaw L. M., Seibyl J., Schuff N., Singleton A., Kieburtz K., Toga A. W., Mollenhauer B., Galasko D., Chahine L. M., Weintraub D., Foroud T., Tosun-Turgut D., Poston K., Arnedo V., Frasier M., Sherer T., and Parkinson’s Progression Markers Initiative. The Parkinson’s progression markers initiative (PPMI)— establishing a PD biomarker cohort. Annals of Clinical and Translational Neurology, 5(12): 1460–1477, 2018.

[19] Collins G. S., Moons K. G. M., Dhiman P., Riley R. D., Beam A. L., Van Calster B., Ghassemi M., Liu X., Reitsma J. B., van Smeden M., Boulesteix A.-L., Camaradou J. C., Celi L. A., Denaxas S., Denniston A. K., Glocker B., Golub R. M., Harvey H., Heinze G., Hoffman M. M., Kengne A. P., Lam E., Lee N., Loder E. W., Maier-Hein L., Mateen B. A., McCradden M. D., Oakden-Rayner L., Ordish J., Parnell R., Rose S., Singh K., Wynants L., and Logullo P. TRIPOD+AI statement: updated guidance for reporting clinical prediction models that use regression or machine learning methods. BMJ, 385:e078378, 2024.

[20] Nasreddine Z. S., Phillips N. A., Bedirian V., Charbonneau S., Whitehead V., Collin I., Cummings J. L., and Chertkow H. The Montreal Cognitive Assessment, MoCA: a brief screening tool for mild cognitive impairment. Journal of the American Geriatrics Society, 53(4):695–699, 2005.

[21] Goetz C. G., Tilley B. C., Shaftman S. R., Stebbins G. T., Fahn S., Martinez-Martin P., Poewe W., Sampaio C., Stern M. B., Dodel R., Dubois B., Holloway R., Jankovic J., Kulisevsky J., Lang A. E., Lees A., Leurgans S., LeWitt P. A., Nyenhuis D., Olanow C. W., Rascol O., Schrag A., Teresi J. A., van Hilten J. J., LaPelle N., and Movement Disorder Society UPDRS Revision Task Force. Movement Disorder Society-sponsored revision of the Unified Parkinson’s disease rating scale (MDS-UPDRS): scale presentation and clinimetric testing results. Movement Disorders, 23(15):2129–2170, 2008.

[22] Cortes C. and Vapnik V. Support-vector networks. Machine Learning, 20(3):273–297, 1995.

[23] Breiman L. Random forests. Machine Learning, 45(1):5–32, 2001.

[24] Chen T. and Guestrin C. XGBoost: a scalable tree boosting system. In Proceedings of the 22nd ACM SIGKDD International Conference on Knowledge Discovery and Data Mining, pages 785–794. ACM, 2016.

[25] Prokhorenkova L., Gusev G., Vorobev A., Dorogush A. V., and Gulin A. CatBoost: unbiased boosting with categorical features. In Advances in Neural Information Processing Systems, volume 31, pages 6638–6648, 2018.

[26] Akiba T., Sano S., Yanase T., Ohta T., and Koyama M. Optuna: a next-generation hyper-parameter optimization framework. In Proceedings of the 25th ACM SIGKDD International Conference on Knowledge Discovery and Data Mining, pages 2623–2631. ACM, 2019.

[27] Lundberg S. M. and Lee S.-I. A unified approach to interpreting model predictions. In Advances in Neural Information Processing Systems, volume 30, pages 4765–4774, 2017.

[28] Demircioğlu A. Applying oversampling before cross-validation will lead to high bias in radiomics. Scientific Reports, 14:11563, 2024.

