## Supplementary material for "Incremental value of routine blood markers for cognitive screening in Parkinson’s disease: a cross-cohort evaluation": S1 File. Supplementary methods, tables, and figures

#### Predictor definitions, units, and missing values

Model development and internal testing used updated raw records from the Parkinson's Progression Markers Initiative (PPMI), targeting a composite cognitive-screening outcome (COG) defined by a Montreal Cognitive Assessment (MoCA) score $< 26$ or a Movement Disorder Society-sponsored revision of the Unified Parkinson's Disease Rating Scale (MDS-UPDRS) I cognitive-impairment item (NP1COG) score $\geq 1$. The external validation dataset comprises participants with Parkinson's disease (PD) and is referred to as the Luoyang PD cohort (LY-PD) in this article. It originated at the First Affiliated Hospital of Henan University of Science and Technology (FAHHAUST) and was labeled FAHHAUST-PD in the source publication [1]. Age used years, height centimeters, weight kilograms, and body mass index (BMI) $kg/m^2$; sex was coded 1 for male and 0 for female. Leukocyte and platelet counts used $10^9$/L, red blood cell count $10^{12}$/L, hemoglobin and total protein g/L, uric acid $\mu$mol/L, and glucose and electrolytes mmol/L. The neutrophil-to-lymphocyte ratio (NLR) was dimensionless. Recorded laboratory units were checked before linking. Inconsistent units and leukocyte subtype counts outside zero to total white blood cell count were set to missing. NLR required a positive lymphocyte denominator. Predictor-specific missingness is summarized in Table S1.

**Table S1. Missing predictor values before training-derived imputation.**

| Predictor | PPMI training | PPMI internal | LY-PD |
| --- | --- | --- | --- |
| Age | 7 | 3 | 0 |
| Sex | 0 | 0 | 0 |
| Height | 64 | 21 | 0 |
| Weight | 64 | 21 | 0 |
| BMI | 64 | 21 | 0 |
| Basophils | 31 | 25 | 0 |
| Eosinophils | 31 | 25 | 2 |
| Hemoglobin | 31 | 24 | 0 |
| Lymphocytes | 31 | 25 | 13 |
| Monocytes | 31 | 25 | 6 |
| NLR | 31 | 25 | 18 |
| Neutrophils | 31 | 25 | 7 |
| Platelets | 44 | 26 | 0 |
| RBC | 31 | 25 | 0 |
| Serum Chloride | 4 | 3 | 0 |
| Serum Glucose | 5 | 4 | 2 |
| Serum Potassium | 7 | 7 | 0 |
| Serum Sodium | 6 | 7 | 0 |
| Serum Uric Acid | 6 | 7 | 2 |
| Total Protein | 6 | 7 | 1 |
| WBC | 31 | 25 | 0 |

Counts include missing values and invalid observations set to missing by uniform validity rules. No outcome component was imputed. **Abbreviations:** BMI, body mass index; NLR, neutrophil-to-lymphocyte ratio.

Continuous predictors used fitting-subset first/99th-percentile capping and median imputation, sex used mode imputation when included, and all included predictors (including binary sex) were standardized to zero mean and unit variance using fitting-subset means and standard deviations. The three sets contained age alone, five basic variables, or all 21 variables. Only their actual columns were preprocessed; participants and outcome labels were identical across sets. Height had to be 100–250 cm inclusive and weight finite and positive before pairing within the original three-month window. BMI was recomputed only from a valid pair. The 64 training participants with unavailable anthropometry included one whose invalid pair was set to missing during cleaning; all 64 were retained for imputation. Full-training descriptive caps were 150.08–192.96 cm for height and 18.18–39.84 $kg/m^2$ for BMI; actual fitting-subset caps were estimated within each fitting operation. No outcome component was imputed.

#### Algorithm and predictor-set development

The complete matrix contained six algorithms—L2-penalized logistic regression (LR; L-BFGS solver, maximum 3,000 iterations), support vector machine (SVM; linear or radial basis function [RBF] kernel with probability estimates from internal five-fold cross-validated Platt scaling via `SVC(probability=True)`), random forest (RF), extreme gradient boosting (XGBoost), CatBoost, and a three-hidden-layer neural network (NN)—crossed with Age-only set, Basic set, and Full set. All 18 strategies used 969 training participants, the same five stratified cross-validation (CV) folds and seed 20261014, independent 100-trial tree-structured Parzen estimator (TPE) searches with

10 startup trials maximizing mean validation-fold area under the receiver operating characteristic (ROC) curve (AUROC), and no class weighting or outcome resampling. Search spaces were shared within algorithm across sets. The development sequence and exploratory extension are described in Section 2.5 of the main manuscript. Search spaces and selected configurations are reported in Tables S2A and S2B, respectively.

Training-only 90:10 splits controlled early stopping: boosted trees used a 5,000-tree cap and patience 50 on AUROC, while NN used a 300-epoch cap and patience 30 on binary cross-entropy. The NN used scikit-learn `MLPClassifier` with three rectified linear unit (ReLU) hidden layers, Adam, and L2 regularization. Training-only stopping fixed final tree or epoch counts before refitting preprocessing and each model on all 969 participants. Out-of-fold (OOF) cutoffs were obtained from the selected configuration and applied unchanged internally and externally; they were not nested-validation performance estimates.

**Table S2A. Shared search spaces across the three predictor sets.**

| Algorithm | Trials per set | Search space |
| --- | --- | --- |
| LR | 100 | C: 0.0001 to 1000 (log) |
| SVM | 100 | kernel: [linear, rbf]; C: 0.001 to 1000 (log); gamma: 0.0001 to 1 (log) if kernel=rbf |
| RF | 100 | n_estimators: 100 to 1000 (integer, step 50); max_depth: [None, 2, 3, 4, 5, 6, 8, 10, 12, 16, 20]; min_samples_split: 2 to 20 (integer, step 1); min_samples_leaf: 1 to 100 (log integer); max_features: 0.03 to 1 (linear) |
| XGBoost | 100 | learning_rate: 0.001 to 0.3 (log); max_depth: 1 to 8 (integer, step 1); min_child_weight: 1 to 20 (log); subsample: 0.3 to 1 (linear); colsample_bytree: 0.5 to 1 (linear); reg_alpha: 0.0001 to 10 (log); reg_lambda: 0.001 to 10 (log); gamma: 0 to 5 (linear) |
| CatBoost | 100 | learning_rate: 0.005 to 0.3 (log); depth: 1 to 8 (integer, step 1); l2_leaf_reg: 1 to 30 (log); random_strength: 0.001 to 10 (log); subsample: 0.5 to 1 (linear); rsm: 0.5 to 1 (linear) |
| NN | 100 | width1: [64, 128, 256, 512]; width2: [32, 64, 128, 256]; width3: [16, 32, 64, 128]; learning_rate: 0.0001 to 0.03 (log); alpha: 1e-06 to 10 (log); batch_size: [32, 64, 128, 256] |

Each algorithm used the same applicable search space in Age-only set, Basic set and Full set, with independent 100-trial TPE searches, 10 startup trials and seed 20261014. Early stopping and preprocessing were training-only; no class weighting or outcome resampling was used.

**Table S2B. Selected configurations for all 18 strategies.**

| Algorithm | Set | CV AUROC | OOF cutoff | Rounds | Selected parameters |
| --- | --- | --- | --- | --- | --- |
| LR | Age-only set | 0.620 | 0.5084 | – | C=0.222487 |
| LR | Basic set | 0.617 | 0.4996 | – | C=0.00434901 |
| LR | Full set | 0.611 | 0.4393 | – | C=0.0548016 |
| SVM | Age-only set | 0.622 | 0.4904 | – | kernel=linear; C=0.00143244 |
| SVM | Basic set | 0.620 | 0.5081 | – | kernel=rbf; C=0.165712; gamma=0.116178 |
| SVM | Full set | 0.611 | 0.4664 | – | kernel=linear; C=0.0123232 |
| RF | Age-only set | 0.627 | 0.4679 | – | n_estimators=450; max_depth=4; min_samples_split=16; min_samples_leaf=95; max_features=0.293777 |
| RF | Basic set | 0.620 | 0.4675 | – | n_estimators=1000; max_depth=2; min_samples_split=12; min_samples_leaf=34; max_features=0.723253 |

Table S2B continued

| Algorithm | Set | CV AUROC | OOF cutoff | Rounds | Selected parameters |
| --- | --- | --- | --- | --- | --- |
| RF | Full set | 0.618 | 0.5076 | – | n_estimators=500; max_depth=2; min_samples_split=5; min_samples_leaf=12; max_features=0.781794 |
| XGBoost | Age-only set | 0.620 | 0.4956 | 78 | learning_rate=0.0437711; max_depth=1; min_child_weight=1.82439; subsample=0.364796; colsample_bytree=0.918219; reg_alpha=0.00834834; reg_lambda=0.493958; gamma=1.56305 |
| XGBoost | Basic set | 0.633 | 0.4905 | 16 | learning_rate=0.00234909; max_depth=5; min_child_weight=4.09006; subsample=0.300629; colsample_bytree=0.826475; reg_alpha=0.000703258; reg_lambda=2.75535; gamma=4.34192 |
| XGBoost | Full set | 0.617 | 0.4903 | 3 | learning_rate=0.00128442; max_depth=7; min_child_weight=12.8079; subsample=0.397374; colsample_bytree=0.673809; reg_alpha=6.42827; reg_lambda=0.00821373; gamma=0.554206 |
| CatBoost | Age-only set | 0.629 | 0.4992 | 17 | learning_rate=0.0203283; depth=7; l2_leaf_reg=19.729; random_strength=2.52144; subsample=0.891111; rsm=0.986915 |
| CatBoost | Basic set | 0.625 | 0.4994 | 29 | learning_rate=0.00892286; depth=6; l2_leaf_reg=4.08946; random_strength=1.80647; subsample=0.880147; rsm=0.685755 |
| CatBoost | Full set | 0.621 | 0.4993 | 46 | learning_rate=0.00929058; depth=3; l2_leaf_reg=18.6408; random_strength=1.07515; subsample=0.900423; rsm=0.75798 |
| NN | Age-only set | 0.631 | 0.4713 | 11 | width1=64; width2=128; width3=16; learning_rate=0.00189413; alpha=0.000141412; batch_size=32 |
| NN | Basic set | 0.630 | 0.5045 | 10 | width1=128; width2=128; width3=16; learning_rate=0.0216251; alpha=0.133897; batch_size=32 |
| NN | Full set | 0.625 | 0.4476 | 2 | width1=128; width2=128; width3=32; learning_rate=0.0070594; alpha=3.99246e-05; batch_size=256 |

CV AUROC is the arithmetic mean of five training validation folds. Rounds are the final tree or epoch counts determined by training-only stopping; a dash denotes an algorithm without early stopping. Each full-precision OOF Youden cutoff was applied unchanged to both evaluation cohorts. CV AUROC is rounded to three decimal places and OOF cutoffs are rounded to four decimal places for display (matching Tables S5A–S5B); operating-point statistics use the full-precision stored cutoffs.

#### Software versions

Training used Python 3.12.15, NumPy 1.26.4, pandas 2.2.2, SciPy 1.13.1, scikit-learn 1.5.1, Optuna 4.7.0, XGBoost 3.0.0 and CatBoost 1.2.8. Performance and interval calculations were computed from the retained prediction arrays using Python 3.14.6, NumPy 2.4.6, pandas 3.0.3, SciPy 1.18.0, scikit-learn 1.9.0 and statsmodels 0.14.6. This statistical postprocessing did not deserialize fitted estimators or generate new model predictions in the later environment.

### Complete discrimination and probability-error results

AUROC and Brier intervals used 2,000 outcome-stratified participant bootstrap samples per cohort, shared across strategies. All 18 strategies are reported for each cohort, irrespective of their performance. Internal and external estimates are reported in Tables S3A and S3B; corresponding ROC curves are shown in Figures S2 and S3.

**Table S3A. Internal PPMI: performance of all 18 strategies.**

| Algorithm | Set | AUROC (95% CI) | Brier (95% CI) |
| --- | --- | --- | --- |
| LR | Age-only set | 0.560 (0.503 to 0.616) | 0.2482 (0.2386 to 0.2577) |
| LR | Basic set | 0.583 (0.528 to 0.638) | 0.2444 (0.2390 to 0.2497) |
| LR | Full set | 0.581 (0.525 to 0.635) | 0.2484 (0.2370 to 0.2602) |
| SVM | Age-only set | 0.560 (0.502 to 0.615) | 0.2471 (0.2402 to 0.2539) |
| SVM | Basic set | 0.588 (0.531 to 0.642) | 0.2445 (0.2353 to 0.2541) |
| SVM | Full set | 0.576 (0.519 to 0.632) | 0.2468 (0.2378 to 0.2562) |
| RF | Age-only set | 0.540 (0.485 to 0.595) | 0.2563 (0.2454 to 0.2676) |
| RF | Basic set | 0.563 (0.507 to 0.619) | 0.2495 (0.2404 to 0.2585) |
| RF | Full set | 0.560 (0.504 to 0.615) | 0.2505 (0.2409 to 0.2602) |
| XGBoost | Age-only set | 0.550 (0.492 to 0.604) | 0.2508 (0.2410 to 0.2610) |
| XGBoost | Basic set | 0.549 (0.494 to 0.603) | 0.2497 (0.2494 to 0.2499) |
| XGBoost | Full set | 0.513 (0.456 to 0.569) | 0.2499 (0.2499 to 0.2499) |
| CatBoost | Age-only set | 0.549 (0.493 to 0.604) | 0.2487 (0.2468 to 0.2506) |
| CatBoost | Basic set | 0.575 (0.518 to 0.629) | 0.2483 (0.2465 to 0.2500) |
| CatBoost | Full set | 0.555 (0.498 to 0.609) | 0.2484 (0.2455 to 0.2514) |
| NN | Age-only set | 0.560 (0.503 to 0.616) | 0.2505 (0.2412 to 0.2602) |
| NN | Basic set | 0.577 (0.521 to 0.632) | 0.2525 (0.2422 to 0.2636) |
| NN | Full set | 0.552 (0.498 to 0.610) | 0.2551 (0.2434 to 0.2659) |

Intervals use 2,000 outcome-stratified participant bootstrap samples. Higher AUROC and lower Brier are favorable. For XGBoost with Full set, predicted probabilities were tightly compressed near 0.490; under outcome-stratified bootstrap with fixed class counts, the resulting Brier scores varied by less than 0.00005 across resamples, yielding identical four-decimal confidence limits. **Abbreviations:** AUROC, area under the receiver operating characteristic curve; CI, confidence interval; LR, logistic regression; SVM, support vector machine; RF, random forest; NN, neural network.

**Table S3B. External LY-PD: performance of all 18 strategies.**

| Algorithm | Set | AUROC (95% CI) | Brier (95% CI) |
| --- | --- | --- | --- |
| LR | Age-only set | 0.724 (0.653 to 0.792) | 0.2142 (0.2023 to 0.2260) |
| LR | Basic set | 0.717 (0.645 to 0.784) | 0.2341 (0.2281 to 0.2402) |
| LR | Full set | 0.653 (0.572 to 0.731) | 0.2178 (0.2025 to 0.2333) |
| SVM | Age-only set | 0.724 (0.653 to 0.792) | 0.2197 (0.2112 to 0.2281) |
| SVM | Basic set | 0.728 (0.655 to 0.794) | 0.2169 (0.2053 to 0.2291) |
| SVM | Full set | 0.663 (0.583 to 0.742) | 0.2209 (0.2089 to 0.2329) |
| RF | Age-only set | 0.693 (0.620 to 0.766) | 0.2170 (0.2024 to 0.2317) |
| RF | Basic set | 0.701 (0.626 to 0.770) | 0.2245 (0.2121 to 0.2374) |
| RF | Full set | 0.687 (0.610 to 0.764) | 0.2192 (0.2050 to 0.2333) |
| XGBoost | Age-only set | 0.717 (0.645 to 0.785) | 0.2115 (0.1981 to 0.2246) |
| XGBoost | Basic set | 0.703 (0.631 to 0.774) | 0.2513 (0.2509 to 0.2516) |
| XGBoost | Full set | 0.607 (0.523 to 0.687) | 0.2524 (0.2524 to 0.2524) |
| CatBoost | Age-only set | 0.712 (0.640 to 0.781) | 0.2417 (0.2392 to 0.2442) |
| CatBoost | Basic set | 0.708 (0.634 to 0.778) | 0.2430 (0.2404 to 0.2456) |
| CatBoost | Full set | 0.686 (0.610 to 0.763) | 0.2375 (0.2332 to 0.2418) |
| NN | Age-only set | 0.723 (0.653 to 0.792) | 0.2156 (0.2026 to 0.2284) |

Table S3B continued

| Algorithm | Set | AUROC (95% CI) | Brier (95% CI) |
|---|---|---|---|
| NN | Basic set | 0.712 (0.639 to 0.780) | 0.2064 (0.1908 to 0.2219) |
| NN | Full set | 0.613 (0.529 to 0.695) | 0.2245 (0.2109 to 0.2389) |

Intervals use 2,000 outcome-stratified participant bootstrap samples. Higher AUROC and lower Brier are favorable. For XGBoost with Full set, predicted probabilities were tightly compressed near 0.490; under outcome-stratified bootstrap with fixed class counts, the resulting Brier scores varied by less than 0.00005 across resamples, yielding identical four-decimal confidence limits. **Abbreviations:** AUROC, area under the receiver operating characteristic curve; CI, confidence interval; LR, logistic regression; SVM, support vector machine; RF, random forest; NN, neural network.

#### Calibration

Calibration-in-the-large used a slope-one offset fit; the freely estimated intercept and slope came from a separate unpenalized binomial model on centered/scaled predicted log odds and were transformed back to the original scale. Intervals used 2,000 ordinary participant bootstrap samples per evaluation cohort, shared across strategies. All 36 rows had 2,000 estimable joint and offset fits. Numerical calibration estimates are reported in Table S4. The LR calibration plots appear in Fig 4 of the main manuscript; the other algorithms are shown in Figures S4 and S5.

**Table S4. Calibration of all 18 strategies in both evaluation cohorts.**

| Sample | Algorithm | Set | Offset intercept (95% CI) | Free intercept (95% CI) | Slope (95% CI) |
|---|---|---|---|---|---|
| Internal | LR | Age-only set | −0.009 (−0.211 to 0.187) | −0.020 (−0.217 to 0.171) | 0.570 (0.095 to 1.047) |
| Internal | LR | Basic set | −0.012 (−0.208 to 0.176) | −0.003 (−0.202 to 0.191) | 1.357 (0.489 to 2.262) |
| Internal | LR | Full set | −0.041 (−0.245 to 0.159) | −0.039 (−0.235 to 0.151) | 0.515 (0.131 to 0.928) |
| Internal | SVM | Age-only set | −0.087 (−0.283 to 0.105) | −0.078 (−0.276 to 0.112) | 0.819 (0.124 to 1.520) |
| Internal | SVM | Basic set | −0.027 (−0.227 to 0.165) | −0.029 (−0.226 to 0.162) | 0.778 (0.283 to 1.286) |
| Internal | SVM | Full set | −0.025 (−0.226 to 0.170) | −0.029 (−0.226 to 0.160) | 0.648 (0.139 to 1.181) |
| Internal | RF | Age-only set | −0.031 (−0.236 to 0.169) | −0.037 (−0.232 to 0.151) | 0.251 (−0.170 to 0.677) |
| Internal | RF | Basic set | −0.018 (−0.218 to 0.174) | −0.028 (−0.223 to 0.160) | 0.514 (0.001 to 1.034) |
| Internal | RF | Full set | −0.015 (−0.212 to 0.176) | −0.028 (−0.223 to 0.158) | 0.462 (−0.028 to 0.958) |
| Internal | XGBoost | Age-only set | −0.036 (−0.236 to 0.161) | −0.038 (−0.233 to 0.153) | 0.456 (−0.011 to 0.910) |
| Internal | XGBoost | Basic set | 0.000 (−0.193 to 0.184) | 0.558 (−0.201 to 1.304) | 15.439 (−3.460 to 33.843) |
| Internal | XGBoost | Full set | 0.001 (−0.193 to 0.184) | 2.738 (−7.321 to 12.713) | 71.074 (−185.021 to 326.013) |
| Internal | CatBoost | Age-only set | −0.031 (−0.225 to 0.157) | −0.023 (−0.221 to 0.166) | 2.089 (−0.418 to 4.568) |
| Internal | CatBoost | Basic set | −0.032 (−0.226 to 0.153) | −0.019 (−0.217 to 0.167) | 3.025 (0.360 to 5.846) |
| Internal | CatBoost | Full set | −0.029 (−0.224 to 0.159) | −0.026 (−0.223 to 0.162) | 1.362 (−0.262 to 3.060) |
| Internal | NN | Age-only set | 0.032 (−0.169 to 0.228) | −0.006 (−0.204 to 0.187) | 0.468 (−0.024 to 0.947) |
| Internal | NN | Basic set | −0.278 (−0.484 to −0.079) | −0.168 (−0.387 to 0.042) | 0.536 (0.129 to 0.961) |
| Internal | NN | Full set | −0.262 (−0.467 to −0.063) | −0.131 (−0.355 to 0.081) | 0.420 (0.007 to 0.832) |
| External | LR | Age-only set | 0.346 (0.065 to 0.622) | 0.199 (−0.148 to 0.525) | 2.163 (1.371 to 3.145) |
| External | LR | Basic set | 0.485 (0.206 to 0.761) | 0.514 (0.202 to 0.826) | 4.181 (2.615 to 6.186) |
| External | LR | Full set | 0.120 (−0.173 to 0.413) | 0.056 (−0.305 to 0.403) | 1.193 (0.643 to 1.867) |
| External | SVM | Age-only set | 0.317 (0.038 to 0.593) | −0.021 (−0.415 to 0.338) | 3.147 (1.987 to 4.577) |
| External | SVM | Basic set | 0.409 (0.126 to 0.686) | 0.353 (0.030 to 0.664) | 2.158 (1.454 to 3.036) |
| External | SVM | Full set | 0.268 (−0.018 to 0.553) | 0.140 (−0.196 to 0.465) | 1.658 (0.956 to 2.518) |
| External | RF | Age-only set | 0.284 (−0.007 to 0.567) | 0.198 (−0.139 to 0.517) | 1.482 (0.872 to 2.149) |
| External | RF | Basic set | 0.448 (0.165 to 0.727) | 0.436 (0.132 to 0.737) | 1.748 (1.053 to 2.602) |
| External | RF | Full set | 0.336 (0.051 to 0.620) | 0.273 (−0.045 to 0.579) | 1.509 (0.880 to 2.227) |
| External | XGBoost | Age-only set | 0.281 (−0.003 to 0.558) | 0.137 (−0.208 to 0.462) | 1.855 (1.212 to 2.631) |
| External | XGBoost | Basic set | 0.522 (0.249 to 0.812) | 2.747 (1.795 to 3.854) | 62.440 (37.049 to 91.201) |
| External | XGBoost | Full set | 0.526 (0.253 to 0.817) | 18.159 (1.543 to 38.302) | 453.112 (26.579 to 969.584) |

Table S4 continued

| Sample | Algorithm | Set | Offset intercept (95% CI) | Free intercept (95% CI) | Slope (95% CI) |
| --- | --- | --- | --- | --- | --- |
| External | CatBoost | Age-only set | 0.455 (0.180 to 0.738) | 0.233 (−0.101 to 0.541) | 9.661 (6.027 to 13.720) |
| External | CatBoost | Basic set | 0.473 (0.196 to 0.755) | 0.397 (0.085 to 0.693) | 8.921 (5.296 to 13.415) |
| External | CatBoost | Full set | 0.430 (0.152 to 0.707) | 0.240 (−0.086 to 0.547) | 4.991 (2.879 to 7.352) |
| External | NN | Age-only set | 0.366 (0.083 to 0.644) | 0.290 (−0.030 to 0.605) | 1.915 (1.248 to 2.730) |
| External | NN | Basic set | 0.012 (−0.280 to 0.294) | −0.157 (−0.563 to 0.216) | 1.400 (0.909 to 2.011) |
| External | NN | Full set | −0.210 (−0.494 to 0.086) | −0.224 (−0.717 to 0.308) | 1.021 (0.368 to 1.749) |

The offset intercept estimates calibration-in-the-large with slope fixed at 1. Free intercept and slope are estimated together using centered/scaled log odds and transformed back to the original scale. Intervals use 2,000 ordinary participant bootstrap samples per cohort, shared across strategies. All 2,000 joint and offset fits succeeded in every row. Large slopes can arise from compressed probability ranges and reflect scale compression rather than clinical effect sizes.

#### Classification at fixed evaluation cutoffs

Wilson 95% intervals describe accuracy, sensitivity and specificity with denominators of all participants, COG-positive participants and COG-negative participants, respectively. Each strategy's training OOF Youden cutoff is fixed for both cohorts. The 0.5 cutoff is a reference; AUROC and Brier do not change between these operating points. Classification results are reported in Tables S5A and S5B for the internal and external cohorts, respectively.

**Table S5A. Internal PPMI: classification at training-derived and fixed thresholds.**

| Algorithm | Set | Cutoff | Accuracy % (95% CI) | Sensitivity % (95% CI) | Specificity % (95% CI) |
| --- | --- | --- | --- | --- | --- |
| LR | Age-only set | OOF 0.5084 | 53.4 (48.6 to 58.1) | 52.0 (45.1 to 58.7) | 54.7 (48.0 to 61.3) |
| LR | Age-only set | 0.5 | 55.0 (50.2 to 59.8) | 56.4 (49.5 to 63.0) | 53.8 (47.1 to 60.4) |
| LR | Basic set | OOF 0.4996 | 58.2 (53.4 to 62.8) | 56.9 (50.0 to 63.5) | 59.4 (52.7 to 65.8) |
| LR | Basic set | 0.5 | 58.2 (53.4 to 62.8) | 56.9 (50.0 to 63.5) | 59.4 (52.7 to 65.8) |
| LR | Full set | OOF 0.4393 | 54.1 (49.3 to 58.8) | 74.0 (67.6 to 79.6) | 34.9 (28.8 to 41.5) |
| LR | Full set | 0.5 | 55.5 (50.7 to 60.2) | 55.4 (48.5 to 62.1) | 55.7 (48.9 to 62.2) |
| SVM | Age-only set | OOF 0.4904 | 55.3 (50.5 to 60.0) | 70.6 (64.0 to 76.4) | 40.6 (34.2 to 47.3) |
| SVM | Age-only set | 0.5 | 56.2 (51.4 to 60.9) | 68.6 (62.0 to 74.6) | 44.3 (37.8 to 51.1) |
| SVM | Basic set | OOF 0.5081 | 56.0 (51.2 to 60.7) | 54.4 (47.6 to 61.1) | 57.5 (50.8 to 64.0) |
| SVM | Basic set | 0.5 | 55.5 (50.7 to 60.2) | 56.4 (49.5 to 63.0) | 54.7 (48.0 to 61.3) |
| SVM | Full set | OOF 0.4664 | 54.3 (49.5 to 59.1) | 68.1 (61.5 to 74.1) | 41.0 (34.6 to 47.8) |
| SVM | Full set | 0.5 | 55.3 (50.5 to 60.0) | 55.4 (48.5 to 62.1) | 55.2 (48.5 to 61.7) |
| RF | Age-only set | OOF 0.4679 | 52.4 (47.6 to 57.2) | 61.8 (54.9 to 68.2) | 43.4 (36.9 to 50.1) |
| RF | Age-only set | 0.5 | 53.6 (48.8 to 58.3) | 46.6 (39.9 to 53.4) | 60.4 (53.7 to 66.7) |
| RF | Basic set | OOF 0.4675 | 54.8 (50.0 to 59.5) | 59.3 (52.5 to 65.8) | 50.5 (43.8 to 57.1) |
| RF | Basic set | 0.5 | 54.8 (50.0 to 59.5) | 52.0 (45.1 to 58.7) | 57.5 (50.8 to 64.0) |
| RF | Full set | OOF 0.5076 | 53.8 (49.0 to 58.6) | 47.5 (40.8 to 54.4) | 59.9 (53.2 to 66.3) |
| RF | Full set | 0.5 | 53.6 (48.8 to 58.3) | 49.0 (42.2 to 55.8) | 58.0 (51.3 to 64.5) |
| XGBoost | Age-only set | OOF 0.4956 | 53.8 (49.0 to 58.6) | 51.5 (44.6 to 58.2) | 56.1 (49.4 to 62.6) |
| XGBoost | Age-only set | 0.5 | 53.8 (49.0 to 58.6) | 51.5 (44.6 to 58.2) | 56.1 (49.4 to 62.6) |
| XGBoost | Basic set | OOF 0.4905 | 52.4 (47.6 to 57.2) | 46.1 (39.4 to 52.9) | 58.5 (51.8 to 64.9) |
| XGBoost | Basic set | 0.5 | 51.0 (46.2 to 55.7) | 0.0 (0.0 to 1.8) | 100.0 (98.2 to 100.0) |
| XGBoost | Full set | OOF 0.4903 | 51.9 (47.1 to 56.7) | 54.4 (47.6 to 61.1) | 49.5 (42.9 to 56.2) |
| XGBoost | Full set | 0.5 | 51.0 (46.2 to 55.7) | 0.0 (0.0 to 1.8) | 100.0 (98.2 to 100.0) |
| CatBoost | Age-only set | OOF 0.4992 | 53.6 (48.8 to 58.3) | 49.0 (42.2 to 55.8) | 58.0 (51.3 to 64.5) |
| CatBoost | Age-only set | 0.5 | 53.6 (48.8 to 58.3) | 49.0 (42.2 to 55.8) | 58.0 (51.3 to 64.5) |

Table S5A continued

| Algorithm | Set | Cutoff | Accuracy % (95% CI) | Sensitivity % (95% CI) | Specificity % (95% CI) |
|---|---|---|---|---|---|
| CatBoost | Basic set | OOF 0.4994 | 54.6 (49.8 to 59.3) | 53.4 (46.6 to 60.1) | 55.7 (48.9 to 62.2) |
| CatBoost | Basic set | 0.5 | 54.8 (50.0 to 59.5) | 52.9 (46.1 to 59.7) | 56.6 (49.9 to 63.1) |
| CatBoost | Full set | OOF 0.4993 | 54.6 (49.8 to 59.3) | 49.5 (42.7 to 56.3) | 59.4 (52.7 to 65.8) |
| CatBoost | Full set | 0.5 | 53.8 (49.0 to 58.6) | 48.0 (41.3 to 54.9) | 59.4 (52.7 to 65.8) |
| NN | Age-only set | OOF 0.4713 | 53.8 (49.0 to 58.6) | 51.5 (44.6 to 58.2) | 56.1 (49.4 to 62.6) |
| NN | Age-only set | 0.5 | 53.6 (48.8 to 58.3) | 46.6 (39.9 to 53.4) | 60.4 (53.7 to 66.7) |
| NN | Basic set | OOF 0.5045 | 55.8 (51.0 to 60.5) | 59.8 (53.0 to 66.3) | 51.9 (45.2 to 58.5) |
| NN | Basic set | 0.5 | 55.3 (50.5 to 60.0) | 60.8 (53.9 to 67.2) | 50.0 (43.3 to 56.7) |
| NN | Full set | OOF 0.4476 | 52.6 (47.8 to 57.4) | 84.3 (78.7 to 88.7) | 22.2 (17.1 to 28.2) |
| NN | Full set | 0.5 | 52.6 (47.8 to 57.4) | 73.5 (67.1 to 79.1) | 32.5 (26.6 to 39.1) |

OOF denotes the training-derived Youden cutoff, fixed for both evaluation cohorts; 0.5 is the reference operating point. Intervals are Wilson score intervals. Denominators are all participants, positive participants and negative participants, respectively. AUROC and Brier are threshold-independent and are reported in Table S3. For XGBoost with Basic set and Full set, compressed predicted probabilities were entirely below 0.5 in both evaluation cohorts, giving 0% sensitivity and 100% specificity at the 0.5 reference threshold.

**Table S5B. External LY-PD: classification at training-derived and fixed thresholds.**

| Algorithm | Set | Cutoff | Accuracy % (95% CI) | Sensitivity % (95% CI) | Specificity % (95% CI) |
|---|---|---|---|---|---|
| LR | Age-only set | OOF 0.5084 | 67.5 (60.7 to 73.7) | 77.0 (68.8 to 83.6) | 52.0 (40.9 to 62.9) |
| LR | Age-only set | 0.5 | 69.0 (62.3 to 75.1) | 82.0 (74.2 to 87.8) | 48.0 (37.1 to 59.1) |
| LR | Basic set | OOF 0.4996 | 65.5 (58.6 to 71.8) | 68.9 (60.2 to 76.4) | 60.0 (48.7 to 70.3) |
| LR | Basic set | 0.5 | 65.5 (58.6 to 71.8) | 68.9 (60.2 to 76.4) | 60.0 (48.7 to 70.3) |
| LR | Full set | OOF 0.4393 | 66.5 (59.6 to 72.7) | 92.6 (86.6 to 96.1) | 24.0 (15.8 to 34.8) |
| LR | Full set | 0.5 | 65.5 (58.6 to 71.8) | 83.6 (76.0 to 89.1) | 36.0 (26.1 to 47.3) |
| SVM | Age-only set | OOF 0.4904 | 71.1 (64.4 to 76.9) | 90.2 (83.6 to 94.3) | 40.0 (29.7 to 51.3) |
| SVM | Age-only set | 0.5 | 71.1 (64.4 to 76.9) | 89.3 (82.6 to 93.7) | 41.3 (30.9 to 52.6) |
| SVM | Basic set | OOF 0.5081 | 65.0 (58.1 to 71.3) | 69.7 (61.0 to 77.1) | 57.3 (46.1 to 67.9) |
| SVM | Basic set | 0.5 | 66.5 (59.6 to 72.7) | 74.6 (66.2 to 81.5) | 53.3 (42.2 to 64.2) |
| SVM | Full set | OOF 0.4664 | 67.5 (60.7 to 73.7) | 89.3 (82.6 to 93.7) | 32.0 (22.5 to 43.2) |
| SVM | Full set | 0.5 | 66.5 (59.6 to 72.7) | 82.0 (74.2 to 87.8) | 41.3 (30.9 to 52.6) |
| RF | Age-only set | OOF 0.4679 | 64.0 (57.0 to 70.3) | 82.0 (74.2 to 87.8) | 34.7 (24.9 to 45.9) |
| RF | Age-only set | 0.5 | 66.0 (59.1 to 72.2) | 73.0 (64.5 to 80.0) | 54.7 (43.4 to 65.4) |
| RF | Basic set | OOF 0.4675 | 68.5 (61.7 to 74.6) | 78.7 (70.6 to 85.0) | 52.0 (40.9 to 62.9) |
| RF | Basic set | 0.5 | 66.5 (59.6 to 72.7) | 73.8 (65.3 to 80.8) | 54.7 (43.4 to 65.4) |
| RF | Full set | OOF 0.5076 | 67.0 (60.2 to 73.2) | 74.6 (66.2 to 81.5) | 54.7 (43.4 to 65.4) |
| RF | Full set | 0.5 | 67.0 (60.2 to 73.2) | 75.4 (67.1 to 82.2) | 53.3 (42.2 to 64.2) |
| XGBoost | Age-only set | OOF 0.4956 | 67.5 (60.7 to 73.7) | 77.0 (68.8 to 83.6) | 52.0 (40.9 to 62.9) |
| XGBoost | Age-only set | 0.5 | 67.5 (60.7 to 73.7) | 77.0 (68.8 to 83.6) | 52.0 (40.9 to 62.9) |
| XGBoost | Basic set | OOF 0.4905 | 66.0 (59.1 to 72.2) | 70.5 (61.9 to 77.9) | 58.7 (47.4 to 69.1) |
| XGBoost | Basic set | 0.5 | 38.1 (31.6 to 45.0) | 0.0 (0.0 to 3.1) | 100.0 (95.1 to 100.0) |
| XGBoost | Full set | OOF 0.4903 | 61.9 (55.0 to 68.4) | 67.2 (58.5 to 74.9) | 53.3 (42.2 to 64.2) |
| XGBoost | Full set | 0.5 | 38.1 (31.6 to 45.0) | 0.0 (0.0 to 3.1) | 100.0 (95.1 to 100.0) |
| CatBoost | Age-only set | OOF 0.4992 | 67.5 (60.7 to 73.7) | 77.0 (68.8 to 83.6) | 52.0 (40.9 to 62.9) |
| CatBoost | Age-only set | 0.5 | 67.5 (60.7 to 73.7) | 77.0 (68.8 to 83.6) | 52.0 (40.9 to 62.9) |
| CatBoost | Basic set | OOF 0.4994 | 67.5 (60.7 to 73.7) | 77.0 (68.8 to 83.6) | 52.0 (40.9 to 62.9) |
| CatBoost | Basic set | 0.5 | 67.5 (60.7 to 73.7) | 77.0 (68.8 to 83.6) | 52.0 (40.9 to 62.9) |
| CatBoost | Full set | OOF 0.4993 | 66.5 (59.6 to 72.7) | 74.6 (66.2 to 81.5) | 53.3 (42.2 to 64.2) |
| CatBoost | Full set | 0.5 | 66.5 (59.6 to 72.7) | 74.6 (66.2 to 81.5) | 53.3 (42.2 to 64.2) |
| NN | Age-only set | OOF 0.4713 | 67.5 (60.7 to 73.7) | 77.0 (68.8 to 83.6) | 52.0 (40.9 to 62.9) |
| NN | Age-only set | 0.5 | 66.0 (59.1 to 72.2) | 73.0 (64.5 to 80.0) | 54.7 (43.4 to 65.4) |

Table S5B continued

| Algorithm | Set | Cutoff | Accuracy % (95% CI) | Sensitivity % (95% CI) | Specificity % (95% CI) |
| --- | --- | --- | --- | --- | --- |
| NN | Basic set | OOF 0.5045 | 69.5 (62.8 to 75.5) | 85.2 (77.9 to 90.5) | 44.0 (33.3 to 55.3) |
| NN | Basic set | 0.5 | 70.1 (63.3 to 76.0) | 86.1 (78.8 to 91.1) | 44.0 (33.3 to 55.3) |
| NN | Full set | OOF 0.4476 | 64.5 (57.6 to 70.8) | 99.2 (95.5 to 99.9) | 8.0 (3.7 to 16.4) |
| NN | Full set | 0.5 | 68.0 (61.2 to 74.1) | 98.4 (94.2 to 99.5) | 18.7 (11.5 to 28.9) |

OOF denotes the training-derived Youden cutoff, fixed for both evaluation cohorts; 0.5 is the reference operating point. Intervals are Wilson score intervals. Denominators are all participants, positive participants and negative participants, respectively. AUROC and Brier are threshold-independent and are reported in Table S3. For XGBoost with Basic set and Full set, compressed predicted probabilities were entirely below 0.5 in both evaluation cohorts, giving 0% sensitivity and 100% specificity at the 0.5 reference threshold.

#### Secondary predictor-set comparisons

The secondary comparisons were Basic set minus Age-only set and Full set minus Age-only set within each algorithm. Their 48 metric records are reported in Table S6 as paired AUROC and Brier intervals. The principal Full set minus Basic set comparisons appear in main Table 3. All differences are richer set minus reference; positive AUROC and negative Brier favor the richer set.

**Table S6. Secondary within-algorithm predictor-set comparisons.**

| Sample | Algorithm | Comparison | AUROC difference (95% CI) | Brier difference (95% CI) |
| --- | --- | --- | --- | --- |
| Internal | LR | Basic set − Age-only set | 0.023 (0.002 to 0.045) | −0.0038 (−0.0089 to 0.0012) |
| Internal | SVM | Basic set − Age-only set | 0.028 (−0.001 to 0.056) | −0.0026 (−0.0078 to 0.0029) |
| Internal | RF | Basic set − Age-only set | 0.023 (−0.006 to 0.050) | −0.0068 (−0.0117 to −0.0019) |
| Internal | XGBoost | Basic set − Age-only set | −0.001 (−0.019 to 0.017) | −0.0012 (−0.0111 to 0.0084) |
| Internal | CatBoost | Basic set − Age-only set | 0.026 (−0.003 to 0.052) | −0.0004 (−0.0012 to 0.0004) |
| Internal | NN | Basic set − Age-only set | 0.017 (−0.003 to 0.035) | 0.0020 (−0.0015 to 0.0056) |
| External | LR | Basic set − Age-only set | −0.007 (−0.028 to 0.015) | 0.0198 (0.0139 to 0.0262) |
| External | SVM | Basic set − Age-only set | 0.004 (−0.023 to 0.031) | −0.0028 (−0.0083 to 0.0029) |
| External | RF | Basic set − Age-only set | 0.008 (−0.023 to 0.040) | 0.0074 (0.0022 to 0.0129) |
| External | XGBoost | Basic set − Age-only set | −0.014 (−0.031 to 0.003) | 0.0398 (0.0271 to 0.0528) |
| External | CatBoost | Basic set − Age-only set | −0.003 (−0.030 to 0.026) | 0.0014 (0.0004 to 0.0023) |
| External | NN | Basic set − Age-only set | −0.012 (−0.029 to 0.005) | −0.0092 (−0.0144 to −0.0041) |
| Internal | LR | Full set − Age-only set | 0.020 (−0.017 to 0.058) | 0.0002 (−0.0070 to 0.0075) |
| Internal | SVM | Full set − Age-only set | 0.017 (−0.019 to 0.053) | −0.0003 (−0.0057 to 0.0051) |
| Internal | RF | Full set − Age-only set | 0.020 (−0.009 to 0.050) | −0.0058 (−0.0106 to −0.0009) |
| Internal | XGBoost | Full set − Age-only set | −0.037 (−0.085 to 0.010) | −0.0009 (−0.0111 to 0.0089) |
| Internal | CatBoost | Full set − Age-only set | 0.006 (−0.020 to 0.031) | −0.0003 (−0.0015 to 0.0009) |
| Internal | NN | Full set − Age-only set | −0.008 (−0.059 to 0.043) | 0.0045 (−0.0055 to 0.0138) |
| External | LR | Full set − Age-only set | −0.071 (−0.135 to −0.008) | 0.0035 (−0.0074 to 0.0146) |
| External | SVM | Full set − Age-only set | −0.060 (−0.121 to −0.0004) | 0.0012 (−0.0070 to 0.0095) |
| External | RF | Full set − Age-only set | −0.006 (−0.045 to 0.037) | 0.0022 (−0.0042 to 0.0083) |
| External | XGBoost | Full set − Age-only set | −0.110 (−0.179 to −0.038) | 0.0409 (0.0278 to 0.0542) |
| External | CatBoost | Full set − Age-only set | −0.026 (−0.059 to 0.008) | −0.0042 (−0.0063 to −0.0022) |
| External | NN | Full set − Age-only set | −0.110 (−0.193 to −0.035) | 0.0090 (−0.0041 to 0.0225) |

Differences are the first named predictor set minus the second named set: the richer set minus the reference. Positive AUROC and negative Brier favor the richer set. Intervals use the same 2,000 outcome-stratified participant bootstrap samples as the principal comparisons. Additional decimal places preserve the sign of nonzero values that would otherwise round to zero.

### Ancillary comparison with the earlier publication

This ancillary comparison is separate from the primary models developed in updated raw PPMI data. It uses the PPMI table released by Wang and Yan [1]; that table was not used for development of the 18 algorithm–predictor-set strategies. The supplied table contained 1,279 participants: 749 PD, 371 prodromal, 157 healthy controls, and two participants with scans without evidence of dopaminergic deficit (SWEDD), with 491 positive and 788 negative labels for COG. Its labels followed MoCA $< 26$ or the supplied cognitive-item field UPDRS1 $\geq 1$. Table S7 summarizes the relevant material correspondence.

**Table S7. Correspondence between the earlier report and released analysis materials.**

| Aspect | Published description | Released material or reconstruction |
| --- | --- | --- |
| PPMI population | 1,122 PD and 157 healthy controls | 749 PD, 371 prodromal, 157 healthy controls, and 2 SWEDD |
| COG rule | Abstract: MoCA $\leq 26$ and UPDRS-I $\geq 1$; Methods: cognitive component $> 1$ | Every supplied label follows MoCA $< 26$ or the supplied cognitive-item score $\geq 1$ |
| Test sample size | Confusion matrices total 316 | A 20% split gives 256 observed records; balancing 788 versus 491 gives 1,576 records and a 316-record split |
| Predictor specification | 21 predictors described (implicitly including BMI) | Released PPMI worksheet contains 20 non-outcome, non-identifier columns (age, sex, height, weight, and 16 blood variables, omitting BMI); 19 displayed predictors were reconstructed (excluding weight) |
| External outcome | Aggregate classification measures reported | Released LY-PD contains 122 COG-positive and 75 COG-negative records |

Count compatibility does not identify the original execution order. **Abbreviations:** SWEDD, scans without evidence of dopaminergic deficit; UPDRS, Unified Parkinson's Disease Rating Scale. UPDRS1 is the supplied cognitive-item field name; UPDRS-I reproduces the earlier report's terminology.

#### Ancillary reconstruction methods

The 19 reconstructed inputs were age, sex, height, and the 16 blood variables. These columns contained no missing values; eight nonpositive height entries were retained as released in this ancillary analysis. Workflow A split observed participants before fitting median imputation and the synthetic minority oversampling technique (SMOTE) within each training subset; evaluation subsets remained observed. Workflow B fitted imputation and SMOTE to the entire table before splitting. Both used an outcome-stratified 80:20 split, seed 42, and SMOTE with five neighbors [2]. Synthetic test records were identified by their appended positions after the original observations.

Four algorithms were reconstructed: RF with maximum depth 12, XGBoost with learning rate 0.05, CatBoost with 1,000 iterations, and a neural network with three hidden layers. Five outer and five inner stratified development folds were used; each parameter search used eight Optuna TPE trials [3], maximizing mean inner-fold AUROC. A separate five-fold search on the entire development sample chose final settings. Neural inputs were standardized within fitting subsets.

RF searched 100, 300, or 600 trees; square-root, 0.5, or 1.0 feature fractions; and minimum leaf sizes 1, 2, or 5. XGBoost searched 300, 600, or 1,000 trees; depths 3, 4, or 6; minimum child weights 1 or 5; row/column fractions 0.8 or 1.0; and L2 regularization 1 or 5. CatBoost searched depths 3, 4, 6, or 8; learning rates 0.03, 0.05, or 0.1; L2 leaf penalties 3 or 10; and subsampling 0.8 or 1.0. NN searched widths 128–64–32 or 256–128–64, dropout 0 or 0.1, learning rates 0.0005–0.005 and weight decay 0.000001–0.001 on logarithmic scales, 80 or 160 epochs, and batch sizes 128 or 256.

#### Ancillary reconstruction results

Workflow A used 1,023 observed development participants and 256 observed test participants, including 98 COG-positive participants. Workflow B expanded the table to 1,576 records and used 1,260 development records and 316 test records, including 63 synthetic test observations. All four tuned algorithms had higher test AUROCs in Workflow B (Table S8). This comparison illustrates sensitivity to evaluation design, rather than validating a model on independent observed patients in Workflow B. The test samples differed between workflows, and no paired A/B effect test was performed.

**Table S8. Ancillary reconstruction using the original published PPMI table.**

| Algorithm | Reported AUROC | Workflow A AUROC (95% CI) | Workflow B AUROC |
| --- | --- | --- | --- |
| RF | 0.83 | 0.626 (0.557 to 0.693) | 0.779 |
| XGBoost | 0.79 | 0.625 (0.554 to 0.692) | 0.789 |
| CatBoost | 0.82 | 0.615 (0.545 to 0.681) | 0.809 |
| NN | 0.66 | 0.567 (0.494 to 0.640) | 0.702 |

This ancillary analysis is separate from primary model development. Reported AUROC values preserve the two decimal places reported in the source publication; reconstructed AUROC estimates are shown to three decimal places. A: split observed participants before training-only SMOTE, development $n = 1,023$, observed test $n = 256$. B: full-table SMOTE before splitting, development $n = 1,260$, test $n = 316$ including 63 synthetic records. B is a non-independent diagnostic scenario. Its score is not assigned an independent-test confidence interval; the workflows do not use identical evaluation participants. **Abbreviations:** RF, random forest; NN, neural network; AUROC, area under the receiver operating characteristic curve; CI, confidence interval; SMOTE, synthetic minority oversampling technique.

### Anthropometric-handling sensitivity in the eight baseline strategies

The sensitivity analysis involved LR with all three predictor sets and the five other algorithms with Full set (Table S9). The cleaned and original-measurement conditions had exactly identical participants, labels, split, other input cells and evaluation arrays. Only height, weight and derived BMI in one training participant differed. Both conditions repeated the same preprocessing, tuning and stopping procedures. LR with Basic set selected $C = 0.04086$ with measurements retained and 0.00435 after cleaning, while best CV AUROC was 0.617426 and 0.617459. Full set LR selected $C = 0.06472$ and 0.05480, respectively. SVM changed from RBF to linear, and XGBoost from 20 final trees to three. These shifts reflect full-pipeline sensitivity across preprocessing, tuning, stopping, and refitting.

**Table S9. Anthropometric-handling sensitivity in the eight baseline strategies.**

| Sample | Algorithm | Set | AUROC cleaned | AUROC retained | Brier cleaned | Brier retained |
| --- | --- | --- | --- | --- | --- | --- |
| Internal | LR | Age-only set | 0.560 | 0.560 | 0.2482 | 0.2482 |
| Internal | LR | Basic set | 0.583 | 0.582 | 0.2444 | 0.2446 |
| Internal | LR | Full set | 0.581 | 0.579 | 0.2484 | 0.2488 |
| Internal | SVM | Full set | 0.576 | 0.542 | 0.2468 | 0.2525 |
| Internal | RF | Full set | 0.560 | 0.553 | 0.2505 | 0.2509 |
| Internal | XGBoost | Full set | 0.513 | 0.556 | 0.2499 | 0.2490 |
| Internal | CatBoost | Full set | 0.555 | 0.551 | 0.2484 | 0.2482 |
| Internal | NN | Full set | 0.552 | 0.574 | 0.2551 | 0.2484 |
| External | LR | Age-only set | 0.724 | 0.724 | 0.2142 | 0.2142 |
| External | LR | Basic set | 0.717 | 0.721 | 0.2341 | 0.2209 |
| External | LR | Full set | 0.653 | 0.656 | 0.2178 | 0.2174 |
| External | SVM | Full set | 0.663 | 0.605 | 0.2209 | 0.2414 |
| External | RF | Full set | 0.687 | 0.680 | 0.2192 | 0.2203 |
| External | XGBoost | Full set | 0.607 | 0.706 | 0.2524 | 0.2474 |
| External | CatBoost | Full set | 0.686 | 0.679 | 0.2375 | 0.2346 |
| External | NN | Full set | 0.613 | 0.638 | 0.2245 | 0.2269 |

The sensitivity analysis covered LR with all three predictor sets and the five other algorithms with Full set. Only three body-measurement input cells in one training participant differed. Both conditions repeated preprocessing, tuning, stopping, and refitting. All other inputs and evaluation participants were identical.

### Supplementary figures

Age distributions by COG status in each evaluation cohort are shown in Figure S1.

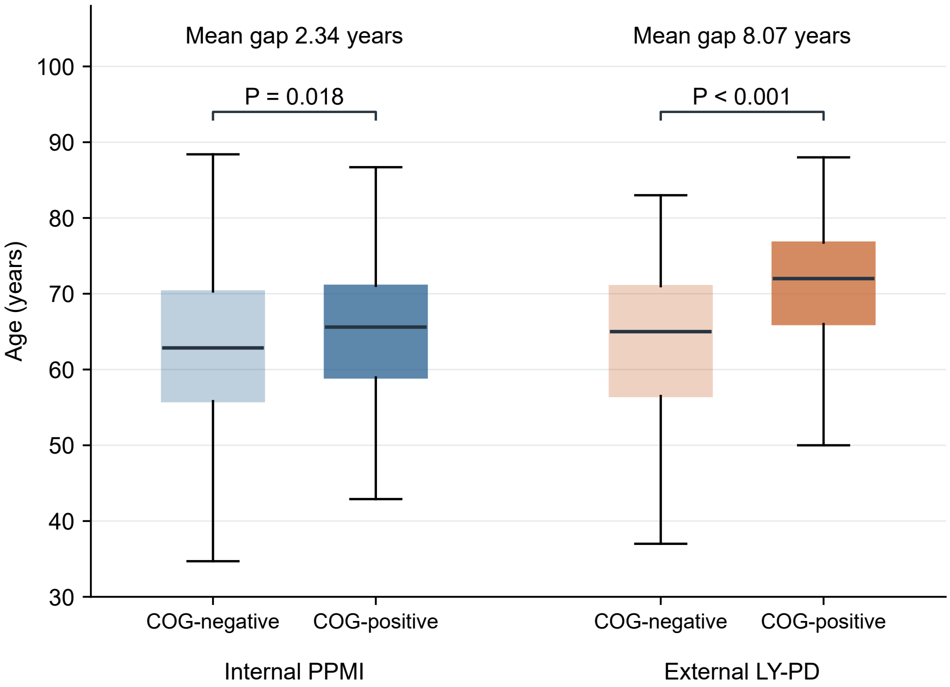



**Figure S1. Observed age by outcome status.** Boxes show the interquartile range and median; whiskers extend to observations within 1.5 interquartile ranges, with outlier points omitted. Age was observed for 413 internal PPMI and 197 external LY-PD participants. Mean-gap annotations are positive minus negative COG groups. P values are from two-sided within-cohort Welch t tests with Holm correction across the two comparisons. **Abbreviations:** PPMI, Parkinson's Progression Markers Initiative; LY-PD, Luoyang PD cohort; COG, composite cognitive-screening outcome.

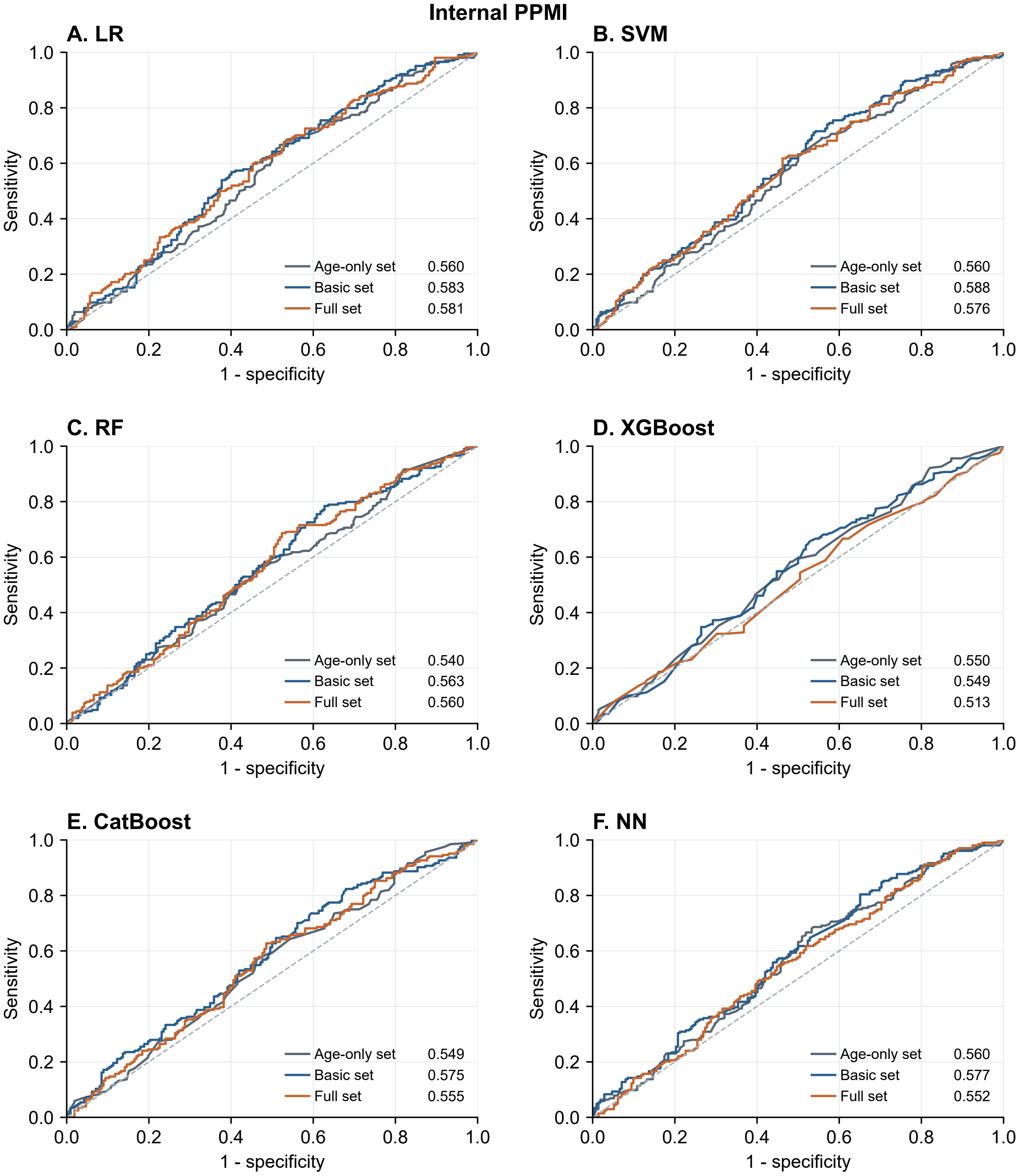


**Figure S2. Internal PPMI ROC curves by algorithm.** Each of six panels shows Age-only set, Basic set and Full set in 416 internal-test participants. Legends give empirical AUROC from the same retained probabilities as the performance tables. The diagonal denotes chance discrimination. **Abbreviations:** PPMI, Parkinson's Progression Markers Initiative; ROC, receiver operating characteristic; AUROC, area under the receiver operating characteristic curve; LR, logistic regression; SVM, support vector machine; RF, random forest; NN, neural network.

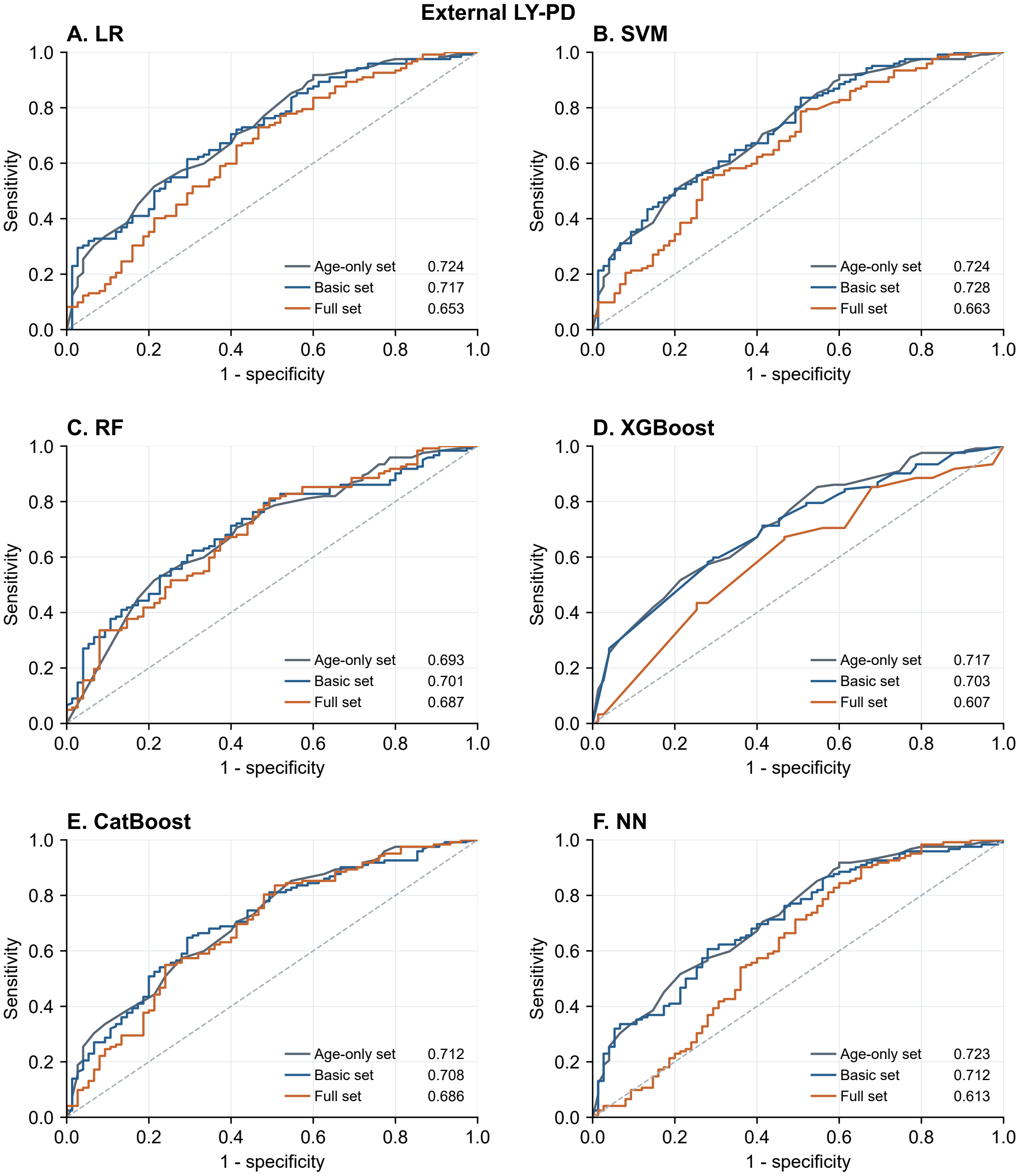



**Figure S3. External LY-PD ROC curves by algorithm.** Each of six panels shows the three sets in 197 external participants. Legends give empirical AUROC; colors and axes match Figure S2. **Abbreviations:** LY-PD, Luoyang PD cohort; ROC, receiver operating characteristic; AUROC, area under the receiver operating characteristic curve; LR, logistic regression; SVM, support vector machine; RF, random forest; NN, neural network.

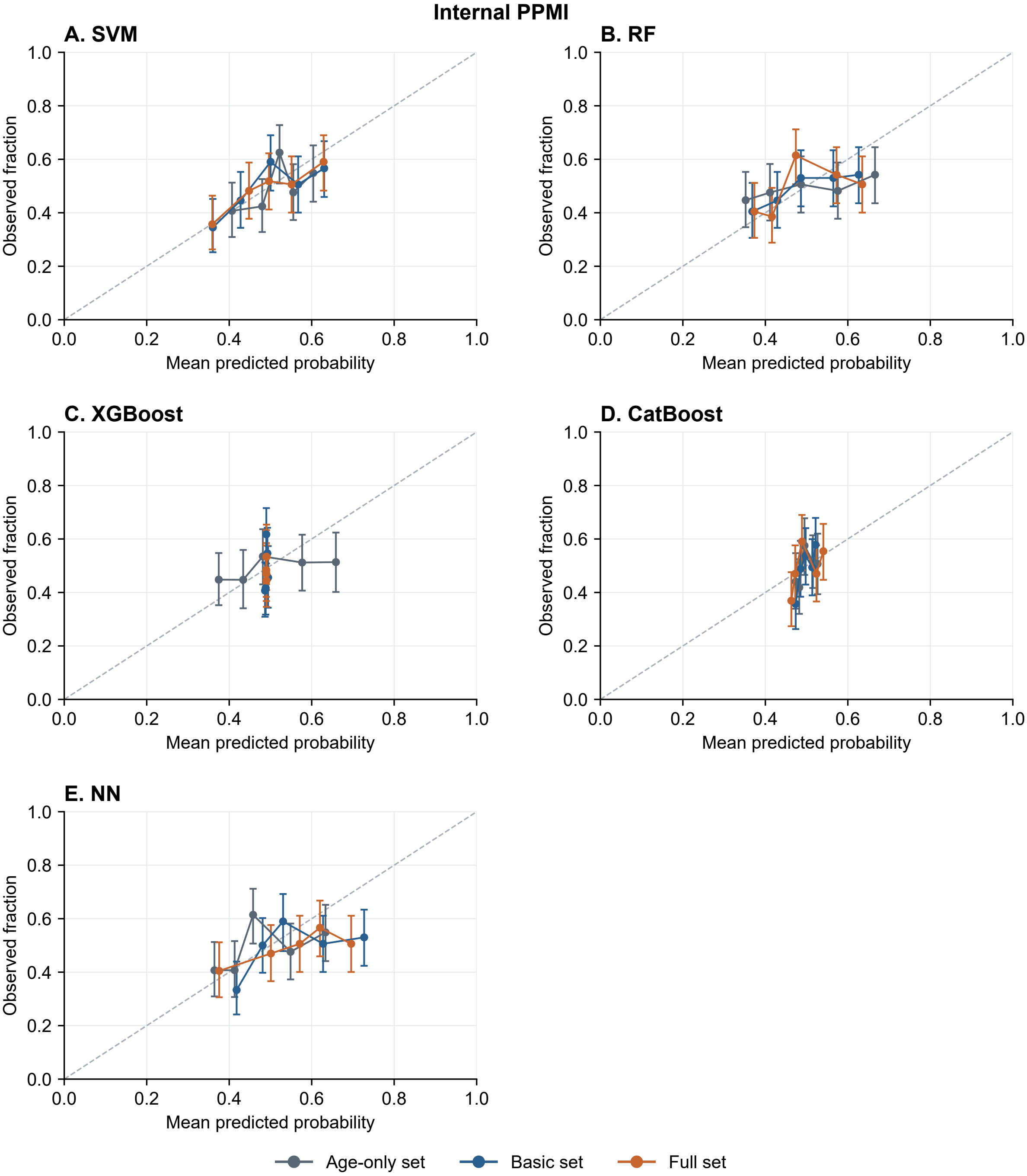


**Figure S4. Internal calibration of the five non-LR algorithms.** Each panel shows the three predictor sets in 416 participants. Points are mean probability and observed fraction in up to five probability-quantile groups, with Wilson 95% intervals. Duplicate quantile boundaries are collapsed; constant scores would yield a single group. **Abbreviations:** PPMI, Parkinson's Progression Markers Initiative; LR, logistic regression; SVM, support vector machine; RF, random forest; NN, neural network.

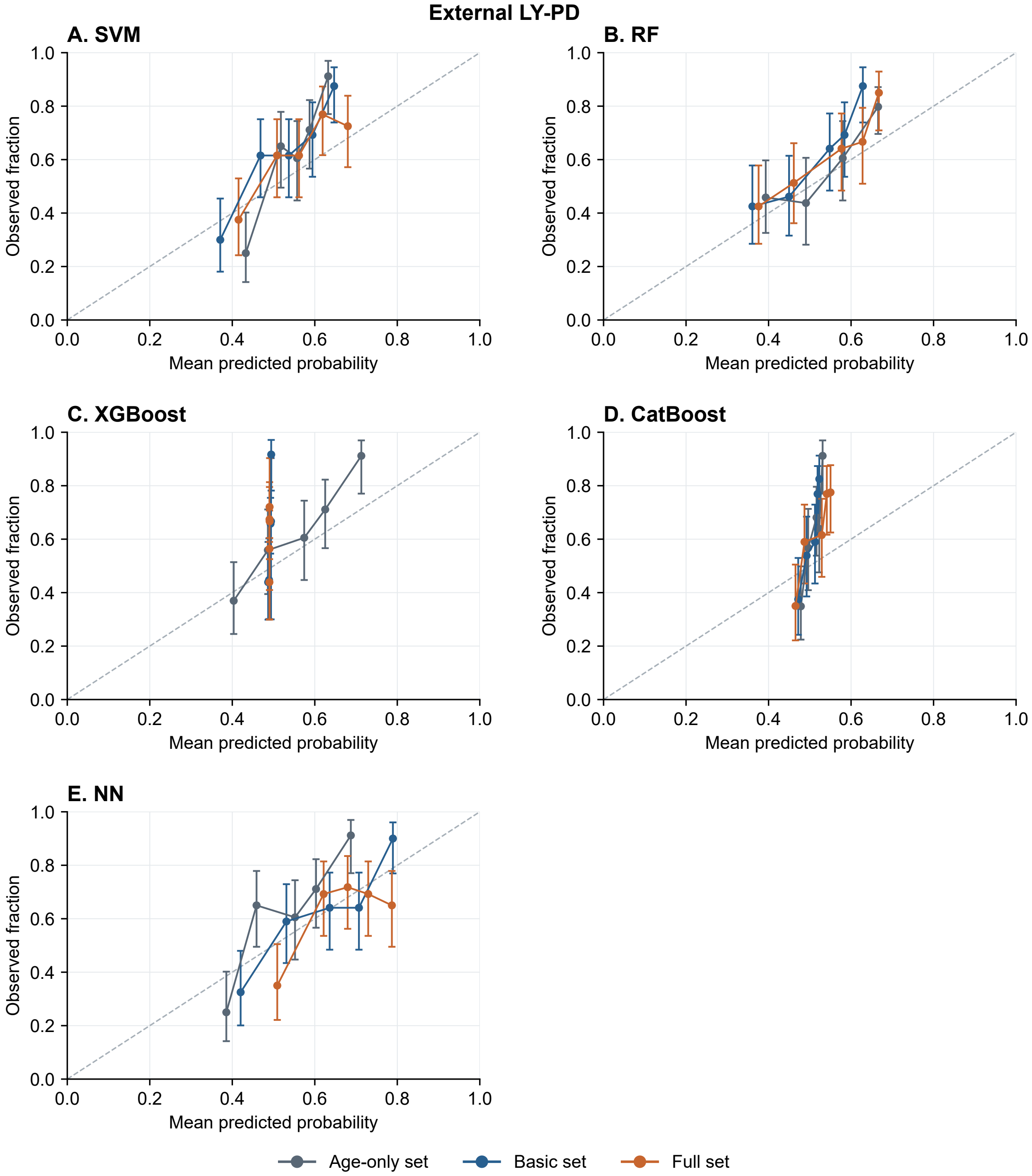


**Figure S5. External calibration of the five non-LR algorithms.** Panels show the three sets in 197 LY-PD participants using the same grouping and Wilson interval rules as Figure S4. LR appears in main Fig 4; complete numerical calibration is in Table S4. **Abbreviations:** LY-PD, Luoyang PD cohort; LR, logistic regression; SVM, support vector machine; RF, random forest; NN, neural network.

### References


[1] Wang Z. and Yan J. Interpretable machine learning for cognitive impairment prediction in Parkinson's disease: a multicenter validation study with SHAP analysis. *Frontiers in Aging Neuroscience*, 17:1688653, 2025.

[2] Chawla N. V., Bowyer K. W., Hall L. O., and Kegelmeyer W. P. SMOTE: Synthetic minority over-sampling technique. *Journal of Artificial Intelligence Research*, 16:321–357, 2002.

[3] Akiba T., Sano S., Yanase T., Ohta T., and Koyama M. Optuna: a next-generation hyperparameter optimization framework. In *Proceedings of the 25th ACM SIGKDD International Conference on Knowledge Discovery and Data Mining*, pages 2623–2631. ACM, 2019.
