## Supplementary material for "Incremental value of routine blood markers for cognitive screening in Parkinson’s disease: a cross-cohort evaluation": S2 File. TRIPOD+AI reporting checklist

### S2 File. TRIPOD+AI Checklist

Item wording follows the official TRIPOD+AI statement (Collins et al., *BMJ* 2024;385:e078378). D, development; E, evaluation; D;E, both. Locations refer to sections, tables, and figures in the main manuscript and its supplementary material (S1 File). Items not applicable or analyses not performed are stated explicitly.

| Item | D/E | Checklist item | Where reported |
|---|---|---|---|
| **Title** | | | |
| 1 | D;E | Identify the study as developing or evaluating the performance of a multivariable prediction model, the target population, and the outcome to be predicted | Title page: identifies cross-cohort evaluation of routine blood markers for cognitive screening in Parkinson's disease |
| **Abstract** | | | |
| 2 | D;E | See TRIPOD+AI for Abstracts checklist | Abstract: structured Background, Methods, Results, and Conclusions covering cohorts, outcome, 18 strategies, internal/external AUROC, Brier, and calibration |
| **Introduction** | | | |
| 3a | D;E | Explain the healthcare context (including whether diagnostic or prognostic) and rationale for developing or evaluating the prediction model, including references to existing models | Section 1: concurrent cognitive screening context in PD, recent routine and specialized blood-biomarker literature, and prior routine-marker study |
| 3b | D;E | Describe the target population and the intended purpose of the prediction model in the context of the care pathway, including its intended users (eg, healthcare professionals, patients, public) | Section 1 () and Section 4.8: clinical cognitive-screening pathway in PD |
| 3c | D;E | Describe any known health inequalities between sociodemographic groups | Not specifically examined; demographic and geographic differences between international PPMI and Chinese LY-PD cohorts are noted in Sections 3.1, 4.5, and 4.7 |
| 4 | D;E | Specify the study objectives, including whether the study describes the development or validation of a prediction model (or both) | Section 1, final paragraph: both model development/internal testing in PPMI and external validation in LY-PD across nested predictor sets |
| **Materials and methods** | | | |
| 5a | D;E | Describe the sources of data separately for the development and evaluation datasets (eg, randomised trial, cohort, routine care or registry data), the rationale for using these data, and representativeness of the data | Section 2.1, Fig 1, and Section 4.7: international observational PPMI cohort (development/internal test) and published hospital LY-PD cohort (external validation) |
| 5b | D;E | Specify the dates of the collected participant data, including start and end of participant accrual; and, if applicable, end of follow-up | Section 2.1: PPMI episodes July 2010–June 2026 (exports dated 13 October 2026, downloaded 14 October 2026); LY-PD recruited 2020–2024 (re-downloaded 14 October 2026); cross-sectional design |
| 6a | D;E | Specify key elements of the study setting (eg, primary care, secondary care, general population) including the number and location of centres | Section 2.1 and Section 4.5: multicenter international PPMI centers and single hospital (FAHHAUST, Luoyang, China) for LY-PD |
| 6b | D;E | Describe the eligibility criteria for study participants | Section 2.2 and Fig 1: PD-only PPMI restriction, valid MoCA and NP1COG within 2 months, blood draw within 0–2 preceding months, earliest eligible episode |
| 6c | D;E | Give details of any treatments received, and how they were handled during model development or evaluation, if relevant | Not included as predictors; study evaluates the 21 routine demographic, anthropometric, and blood variables matching the shared external panel (Section 2.3) |
| 7 | D;E | Describe any data pre-processing and quality checking, including whether this was similar across relevant sociodemographic groups | Sections 2.2 and 2.4 (, 167–179) and S1 File: uniform validity rules, 1st/99th percentile capping, median/mode imputation, and standardization applied identically across all participants |
| 8a | D;E | Clearly define the outcome that is being predicted and the time horizon, including how and when assessed, the rationale for choosing this outcome, and whether the method of outcome assessment is consistent across sociodemographic groups | Section 2.3: concurrent composite cognitive-screening outcome (COG: MoCA $< 26$ or MDS-UPDRS I cognitive item NP1COG $\geq 1$, both observed, no imputation) |
| 8b | D;E | If outcome assessment requires subjective interpretation, describe the qualifications and demographic characteristics of the outcome assessors | Standardized scale-based rule (MoCA and NP1COG); individual assessor qualifications were unavailable in de-identified secondary data (Section 2.1) |
| 8c | D;E | Report any actions to blind assessment of the outcome to be predicted | Not applicable to secondary analysis of existing cohorts; cognitive scores and laboratory measurements were recorded independently under original study protocols |
| 9a | D | Describe the choice of initial predictors (eg, literature, previous models, all available predictors) and any pre-selection of predictors before model building | Section 2.3: three fixed nested predictor sets (Age-only, 5-predictor Basic, 21-predictor Full matching shared routine panel); no feature selection (Section 2.5) |

**S2 File. TRIPOD+AI Checklist (continued)**

| Item | D/E | Checklist item | Where reported |
| --- | --- | --- | --- |
| 9b | D;E | Clearly define all predictors, including how and when they were measured (and any actions to blind assessment of predictors for the outcome and other predictors) | Sections 2.2–2.3 and S1 File (, Table S1): definitions, units, temporal alignment windows, and laboratory precedence rules |
| 9c | D;E | If predictor measurement requires subjective interpretation, describe the qualifications and demographic characteristics of the predictor assessors | Predictors are objective demographic, anthropometric, and routine clinical-laboratory analytes; individual technician details were unavailable |
| 10 | D;E | Explain how the study size was arrived at (separately for development and evaluation), and justify that the study size was sufficient to answer the research question. Include details of any sample size calculation | Section 2.1, Section 3.1, Fig 1, and Section 4.7: all eligible participants included without formal power calculation; external sample-size power limitation discussed |
| 11 | D;E | Describe how missing data were handled. Provide reasons for omitting any data | Section 2.4, Section 3.1, Table 1, and S1 File (, Table S1): no complete-case exclusion; training-only median/mode imputation; invalid measurements set to missing |
| 12a | D | Describe how the data were used (eg, for development and evaluation of model performance) in the analysis, including whether the data were partitioned, considering any sample size requirements | Section 2.5 and Fig 1: participant-level 70:30 stratified split (969 train / 416 internal test), 5-fold CV, 90:10 training-only stopping splits, and independent 197-patient external cohort |
| 12b | D | Depending on the type of model, describe how predictors were handled in the analyses (functional form, rescaling, transformation, or any standardisation) | Section 2.4 and S1 File: fitting-subset 1%–99% capping, median/mode imputation, and z-score standardization of all included predictors (including binary sex) |
| 12c | D | Specify the type of model, rationale, all model building steps, including any hyperparameter tuning, and method for internal validation | Section 2.5 and S1 File (, Tables S2A–S2B): six algorithms (LR, SVM, RF, XGBoost, CatBoost, NN), 100-trial Optuna TPE tuning, early stopping, and final refitting |
| 12d | D;E | Describe if and how any heterogeneity in estimates of model parameter values and model performance was handled and quantified across clusters (eg, hospitals, countries). See TRIPOD-Cluster for additional considerations | Site-level clustering/harmonization across PPMI centers was not modeled; cross-cohort heterogeneity between multicenter PPMI and single-center LY-PD is addressed in Sections 4.5 and 4.7 (, 461–464) |
| 12e | D;E | Specify all measures and plots used (and their rationale) to evaluate model performance (eg, discrimination, calibration, clinical utility) and, if relevant, to compare multiple models | Section 2.6: AUROC, empirical ROC curves, Brier score, calibration-in-the-large, calibration slope, quantile calibration plots, threshold classification metrics, and paired 2,000-sample bootstrap differences |
| 12f | E | Describe any model updating (eg, recalibration) arising from the model evaluation, either overall or for particular sociodemographic groups or settings | Section 2.5: frozen models were applied unchanged to both evaluation cohorts without recalibration or updating |
| 12g | E | For model evaluation, describe how the model predictions were calculated (eg, formula, code, object, application programming interface) | Sections 2.5–2.6 and S1 File: frozen preprocessing and estimator pipelines executed in Python; code publicly available on GitHub |
| 13 | D;E | If class imbalance methods were used, state why and how this was done, and any subsequent methods to recalibrate the model or the model predictions | Section 2.5: no class weighting or outcome-based resampling was used in primary modeling; ancillary SMOTE workflow comparison is reported separately in S1 File (, Tables S7–S8) |
| 14 | D;E | Describe any approaches that were used to address model fairness and their rationale | No formal algorithmic fairness adjustment or subgroup-fairness audit was performed |
| 15 | D | Specify the output of the prediction model (eg, probabilities, classification). Provide details and rationale for any classification and how the thresholds were identified | Section 2.6 and S1 File (, Tables S5A–S5B): predicted probabilities of COG positivity; training OOF Youden cutoffs fixed for evaluation alongside 0.5 reference cutoff |
| 16 | D;E | Identify any differences between the development and evaluation data in healthcare setting, eligibility criteria, outcome, and predictors | Sections 2.1–2.3, Table 1, Table 4, and Section 4.5: international multicenter PPMI vs single-hospital LY-PD, differences in age, MoCA, anthropometry, and blood analytes |
| 17 | D;E | Name the institutional research board or ethics committee that approved the study and describe the participant informed consent or the ethics committee waiver of informed consent | Section 2.1: PPMI site IRBs and written consent; Ethics Committee of the First Affiliated Hospital of Henan University of Science and Technology (approval no. 2024-496) and written consent; secondary de-identified analysis with no author access to identifiable data |
| **Open science** | | | |
| 18a | D;E | Give the source of funding and the role of the funders for the present study | Declarations (Funding): NSFC Grant 31900710, Nanhu Scholars Program, Graduate Research Innovation Fund; funders had no role |
| 18b | D;E | Declare any conflicts of interest and financial disclosures for all authors | Declarations (Competing interests): no competing interests exist |
| 18c | D;E | Indicate where the study protocol can be accessed or state that a protocol was not prepared | No prospective study protocol was published; full executable workflow rules are documented in the public repository |
| 18d | D;E | Provide registration information for the study, including register name and registration number, or state that the study was not registered | This retrospective secondary analysis was not registered |

**S2 File. TRIPOD+AI Checklist (continued)**

| Item | D/E | Checklist item | Where reported |
| --- | --- | --- | --- |
| 18e | D;E | Provide details of the availability of the study data | Declarations (Data availability) and Acknowledgments: PPMI data portal (RRID:SCR_006431) and published LY-PD supplementary appendix |
| 18f | D;E | Provide details of the availability of the analytical code | Section 2.6 and Declarations (Code availability): https://github.com/yuzhounh/pd-blood-cognitive-screening |
| **Patient and public involvement** | | | |
| 19 | D;E | Provide details of any patient and public involvement during the design, conduct, reporting, interpretation, or dissemination of the study or state no involvement | No patient or public involvement in this retrospective secondary analysis of existing de-identified cohorts |
| **Results** | | | |
| 20a | D;E | Describe the flow of participants through the study, including the number of participants with and without the outcome and, if applicable, a summary of the follow-up time. A diagram may be helpful | Section 3.1 and Fig 1: 2,263 PPMI PD → 1,385 eligible (969 train [475 COG+], 416 internal [204 COG+]) and 197 external LY-PD (122 COG+); cross-sectional |
| 20b | D;E | Report the characteristics overall and, where applicable, for each data source or setting, including the key dates, key predictors (including demographics), treatments received, sample size, number of outcome events, follow-up time, and amount of missing data. A table may be helpful. Report any differences across key demographic groups | Section 3.1, Table 1, Table 4, and S1 File (Table S1, Fig S1) |
| 20c | E | For model evaluation, show a comparison with the development data of the distribution of important predictors (demographics, predictors, and outcome) | Table 1, Table 4, Section 3.4, and S1 File (Fig S1): side-by-side comparison of PPMI training, PPMI internal test, and external LY-PD |
| 21 | D;E | Specify the number of participants and outcome events in each analysis (eg, for model development, hyperparameter tuning, model evaluation) | Sections 2.5 and 3.1 () and Fig 1: all 18 strategies trained on identical 969 (475 COG+) and evaluated on 416 (204 COG+) and 197 (122 COG+) |
| 22 | D | Provide details of the full prediction model (eg, formula, code, object, application programming interface) to allow predictions in new individuals and to enable third party evaluation and implementation, including any restrictions to access or reuse (eg, freely available, proprietary) | S1 File (Tables S2A–S2B, Software versions) and public GitHub repository (https://github.com/yuzhounh/pd-blood-cognitive-screening) containing full preprocessing, search spaces, selected parameters, and code |
| 23a | D;E | Report model performance estimates with confidence intervals, including for any key subgroups (eg, sociodemographic). Consider plots to aid presentation | Sections 3.2–3.5, Tables 2–3, Figs 2–4, and S1 File (Tables S3–S6, S9; Figs S2–S5); no sociodemographic subgroup analyses |
| 23b | D;E | If examined, report results of any heterogeneity in model performance across clusters. See TRIPOD-Cluster for additional details | Not examined across PPMI sites; internal vs external cohort differences reported throughout Section 3 |
| 24 | E | Report the results from any model updating, including the updated model and subsequent performance | Not applicable; no model updating or recalibration was performed on evaluation cohorts (Section 2.5) |
| **Discussion** | | | |
| 25 | D;E | Give an overall interpretation of the main results, including issues of fairness in the context of the objectives and previous studies | Sections 4.1–4.6: interpretation of negative external blood-panel increments, algorithm-dependent Brier changes, calibration compression, case mix, and comparison with prior biomarker studies |
| 26 | D;E | Discuss any limitations of the study (such as a non-representative sample, sample size, overfitting, missing data) and their effects on any biases, statistical uncertainty, and generalisability | Section 4.7: single-hospital external cohort ($n = 197$), unharmonized multicenter assays, concurrent screening phenotype, exploratory 18-strategy extension, conditional single-split intervals, and anthropometric sensitivity |
| 27a | D | Describe how poor quality or unavailable input data (eg, predictor values) should be assessed and handled when implementing the prediction model | Section 2.4, Section 4.3, and Section 4.7: input validity checks and sensitivity to single implausible record |
| 27b | D | Specify whether users will be required to interact in the handling of the input data or use of the model, and what level of expertise is required of users | Section 4.8 and Section 5: models are not recommended for clinical deployment without prospective validation; formal cognitive assessment remains central |
| 27c | D;E | Discuss any next steps for future research, with a specific view to applicability and generalisability of the model | Section 4.8 and Section 5: prospective studies with formal cognitive endpoints, defined clinical actions, and multi-site external validation |
